# Accounting for the Asymptomatic Reservoir: Subnational Malaria Transmission Dynamics and Intervention Effectiveness in Cameroon Using an Age Stratified Model

**DOI:** 10.64898/2026.12.01.26369274

**Authors:** Akindeh M. Nji, Wilson C. Likeufack, Taiwo M. Adegoke, Nakul Chitnis, Philip Anyanwu, Albert Franck Zeh, Prosper Laurent Messe Fouda, Gillian Stresman, Liwang Cui, Christophe Antonio-Nkondjio, Jude D. Bigoga, Ali Innocent, Wilfred F. Mbacham, Sheetal Silal

**Author notes:** Corresponding author: Akindeh M. Nji.

## Abstract

**Background:** Malaria remains a major public health challenge in Cameroon, where transmission intensity varies substantially across the country despite the scale up of control measures. A large proportion of infections are asymptomatic or submicroscopic, evading routine surveillance while continuing to contribute to transmission. We assessed how the ratio of asymptomatic to symptomatic infections may change under different future intervention scenarios.

**Methods:** We developed a deterministic compartmental model of *Plasmodium falciparum* transmission for each region in Cameroon, stratifying the human population into children under five years and individuals aged five years and above. The age groups were distinguished by their probabilities of developing symptomatic infection. The model was calibrated using monthly age specific reported malaria cases from 2015 to 2024 and survey based malaria prevalence estimates among children. Historical intervention coverage was incorporated into the transmission dynamics, while variations in case detection and reporting were accounted for through an observation model informed by malaria testing and reporting data. We then simulated scenarios for 2025 to 2030 to evaluate the potential effects of insecticide treated nets (ITNs), seasonal malaria chemoprevention (SMC), indoor residual spraying (IRS), and the RTS,S and R21 malaria vaccines on transmission and disease burden.

**Results:** Under current interventions, the model estimated 106 (95% UI 101 to 117) asymptomatic or submicroscopic infections for every symptomatic infection in 2025, and people aged five years and over carried 92% of all asymptomatic infections. Every intervention that reduced clinical malaria raised this ratio, which reached 222 under the full package in 2030. Over 2025 to 2030, replacing standard nets with newer ITN products (nets with piperonyl butoxide or dual active ingredient nets) at about the current net use averted 9% to 18% of clinical episodes, whereas raising ITN use to 68% and 86% averted 37% and 60%.

**Conclusion:** Declining reported malaria cases do not necessarily indicate declining transmission. As interventions reduce symptomatic disease, an increasing proportion of infections may remain asymptomatic and undetected by routine surveillance. These findings highlight the importance of incorporating age stratified asymptomatic infection dynamics into malaria transmission models to complement routine case surveillance, improve interpretation of observed trends, and inform intervention planning.

## 1. Introduction

Malaria remains a major public health challenge in sub-Saharan Africa (SSA), with Cameroon contributing substantially to the regional and global disease burden. In 2024, Cameroon accounted for approximately 7.6 million malaria cases and 11,700 malaria-related deaths, representing 2.7% and 1.9% of the corresponding global estimates, respectively (World Health Organization 2025a, 2025b). As one of the countries included in the High Burden to High Impact initiative, Cameroon continues to face substantial challenges in reducing malaria morbidity and mortality (World Health Organization and RBM Partnership to End Malaria 2019). However, malaria transmission is not uniform across the country. The North and Far North regions experience pronounced seasonal transmission, whereas much of the southern and coastal regions experience relatively persistent transmission throughout the year (World Health Organization 2024a). These geographical differences, together with variation in population characteristics and intervention implementation, highlight the importance of subnational approaches to malaria control.

Malaria prevention and control in Cameroon have relied on insecticide-treated nets (ITNs), seasonal malaria chemoprevention (SMC), intermittent preventive treatment in pregnancy, and effective case management. The introduction of the RTS,S malaria vaccine in selected health districts in 2024 further expanded the available prevention strategies (Pryce et al. 2018; SMC Alliance 2024; Ndoula et al. 2024). Nevertheless, the effectiveness of these interventions depends on several interacting factors, including transmission intensity, intervention coverage, adherence, vector susceptibility, and the demographic distribution of infection. Consequently, interventions that achieve substantial reductions in clinical malaria may not produce equivalent reductions in the underlying prevalence of infection. Understanding these differences is particularly important when evaluating the longer-term effects of intervention scale-up.

An important challenge for malaria control is the persistence of asymptomatic and submicroscopic *Plasmodium falciparum* infections. Individuals with asymptomatic infections may remain untreated because they do not experience symptoms that prompt care-seeking, while submicroscopic infections may escape detection by conventional diagnostic methods. Although the infectiousness of individual carriers varies, these infections can contribute to the human reservoir from which mosquitoes acquire parasites, thereby sustaining transmission even when reported clinical malaria declines (Lindblade et al. 2013; Bousema et al. 2014; Okell et al. 2012; Whittaker et al. 2021). Routine surveillance, which predominantly records patients who seek care and receive a malaria diagnosis, therefore provides an incomplete representation of the total infection burden.

The relationship between symptomatic and asymptomatic malaria is also influenced by age and acquired immunity. Repeated exposure to *P. falciparum* can lead to the development of partial clinical immunity, reducing the probability that an infection produces recognizable symptoms without necessarily preventing infection (Langhorne et al. 2008; Doolan et al. 2009). Young children are generally more vulnerable to symptomatic disease, whereas older children and adults may experience infections without clinical manifestations. Consequently, the distribution of asymptomatic infections across age groups may differ substantially from the distribution of reported malaria cases (Griffin et al. 2014; Walldorf et al. 2015). Because older age groups represent a substantial proportion of the population, their contribution to the prevalence of asymptomatic infection warrants explicit consideration. However, the number of infected individuals should not be interpreted as equivalent to their contribution to mosquito infection, which also depends on infectiousness and exposure to mosquito bites (Gonçalves et al. 2017).

Mathematical transmission models provide a framework for examining these relationships by linking observed clinical malaria to the underlying processes of infection, immunity, recovery, and transmission. Compartmental and individual-based models have been used extensively to investigate malaria epidemiology and evaluate control strategies (Griffin et al. 2010; Mandal et al. 2011; Smith et al. 2012; Winskill et al. 2017). Nevertheless, model-based estimates can be sensitive to assumptions about population heterogeneity, historical intervention exposure, and the relationship between infections and reported cases. In particular, calibrating transmission models to routine surveillance data without adequately representing changes in testing, reporting completeness, and intervention coverage may lead to incorrect attribution of temporal changes in reported malaria burden. These challenges become especially important when models are used to compare prospective interventions across settings with different transmission patterns.

Despite advances in malaria modelling, uncertainty remains about how intervention scale-up may alter the relative prevalence of asymptomatic and symptomatic infections across geographically heterogeneous populations. A systematic review cited in the existing manuscript identified incomplete representation of asymptomatic infections, population heterogeneity, and surveillance limitations as continuing challenges in malaria transmission modelling (Adegoke et al. 2026). In Cameroon, these challenges are particularly relevant because malaria control strategies must accommodate differences in transmission seasonality, age-related clinical immunity, and intervention implementation across ten administrative regions. An approach that combines age-stratified transmission dynamics, historical intervention information, and adjustments for surveillance reporting can help investigate how reductions in clinical disease relate to changes in the underlying infection reservoir.

The present study aimed to estimate how the ratio of asymptomatic to symptomatic *P. falciparum* infections varies across Cameroon’s ten administrative regions under alternative malaria control strategies projected for 2025–2030. We developed a deterministic compartmental transmission model distinguishing children younger than five years from individuals aged five years and older, with age-specific probabilities of symptomatic infection. The model was calibrated using monthly age-specific malaria surveillance data from 2015 to 2024 and survey-based parasite prevalence estimates, while accounting for historical intervention coverage and variation in case detection and reporting. We subsequently evaluated intervention scenarios involving ITNs, SMC, indoor residual spraying, and the RTS,S and R21 malaria vaccines. The analysis focused on projected changes in the asymptomatic-to-symptomatic infection ratio, clinical malaria burden, and clinical episodes averted across regions and age groups. By examining these outcomes jointly, the study seeks to inform the interpretation of routine surveillance trends and the design of geographically targeted malaria control strategies in Cameroon.

## 2. Methods

### 2.1 Study setting and data sources

The study covers the ten administrative regions of Cameroon. Monthly routine malaria surveillance data, parasite prevalence surveys, regional population estimates and rainfall observations provided the empirical basis for the model.

We used monthly malaria cases reported by the 203 health districts to the national health information system from January 2015 to October 2024, grouped into two age groups: children under five years and people aged five years and over (older children, adults and pregnant women). Severe cases were 70% as numerous as uncomplicated cases, far more than the small share of clinical episodes that become severe (Griffin et al. 2014); the severe category therefore largely records admissions, and we used the total of uncomplicated and severe cases as the clinical episodes recorded in health facilities. We anchored the infection level on the prevalence of a positive rapid diagnostic test (RDT) in children aged 6 to 59 months in each region from the 2018 Demographic and Health Survey and the 2022 Malaria Indicator Survey (Institut National de la Statistique and ICF 2020; Institut National de la Statistique 2023). Population data came from the United Nations World Population Prospects 2024 and the regional projections of the National Institute of Statistics (United Nations, Department of Economic and Social Affairs, Population Division 2024; Bureau Central des Recensements et des Études de Population 2010).

#### Rainfall and seasonal transmission data

To parameterise climatic seasonality we used dekadal rainfall by region for 2005 to 2024, that is, rainfall totals for periods of about ten days, three in each month, from the Climate Hazards Group InfraRed Precipitation with Station data (CHIRPS) (Funk et al. 2015; World Food Programme 2026). Monthly rainfall, divided by its long term mean, was fitted in each region by nonlinear least squares with the seasonal function used in the model,

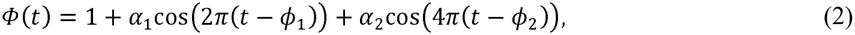

where *t* is time in years from 1 January. The first term gives one peak per year, as in the north; the second allows the two rainy seasons of the southern and central regions. The fit explained between 87% and 98% of the variation of the monthly climatology (Table S3, Figure S2). The fitted timings, moved 1.5 months later to allow for the growth of the mosquito population (Laneri et al. 2010), and half the fitted amplitudes were the starting values of the seasonal parameters of transmission, which were then estimated with the other parameters (Section 2.3).

### 2.2 Age-stratified malaria transmission model

We formulated a deterministic compartmental model built on the Ross and Macdonald theory (Smith et al. 2012; Reiner et al. 2013), with each region modelled separately (Figure 1). The human population is divided into two age groups, children under five years and people aged five years and over, each with the same nine compartments described below, and the mosquito population into susceptible, exposed and infectious mosquitoes. Parameter values and sources are given in Table S1 and the assumptions in Section S2 of the supplementary material.

**Figure 1.**
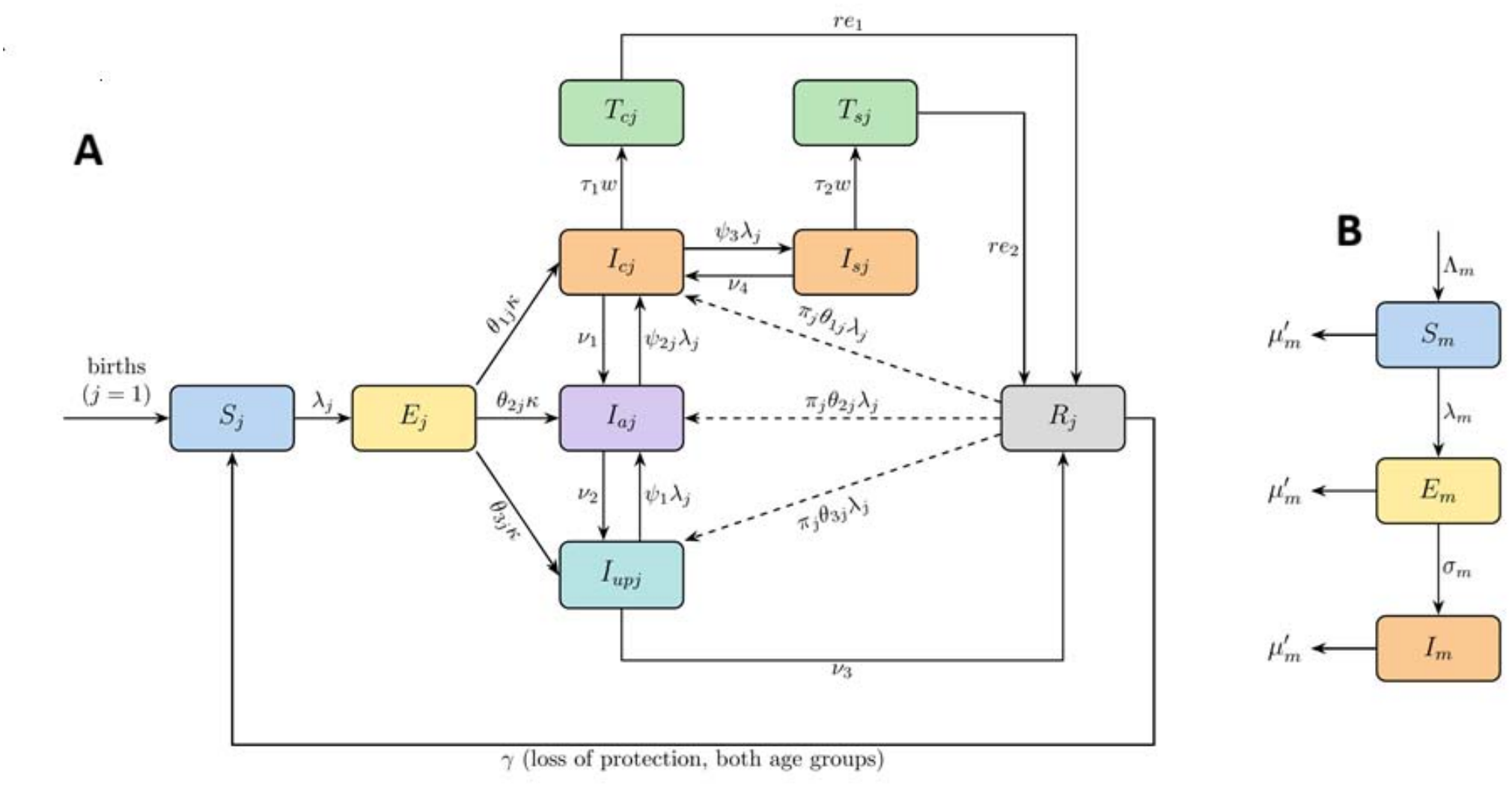
(A) Flows within age group j, which are the same in both age groups: solid arrows show infection, progression, treatment, recovery and loss of protection, dashed arrows reinfection of recovered people. The age groups differ in the clinical probability θ_1j_ (and so in θ_2j_, θ_3j_ and ψ_2j_), in the relative reinfection rate of recovered people π_j_, in the relative biting rate ρ_j_, and in the protection given by SMC and vaccines, which reaches children under five only. (B) Mosquitoes, with mortality µ_m_’= µ_m_ + δ_IRS_(t). Colours mark the type of compartment: susceptible (blue), exposed (yellow), clinical and severe (orange), treated (green), asymptomatic (purple), submicroscopic (teal) and recovered (grey).

The two age groups were chosen for three reasons. First, the national health information system records malaria cases for children under five and for older children and adults together, so the case series used for calibration exist only for these two groups; the surveys measured parasite prevalence in children aged 6 to 59 months only (Institut National de la Statistique and ICF 2020; Institut National de la Statistique 2023). A finer split of people aged five and over, for example into 5 to 14, 15 to 49 and 50 years and over, would add clinical probabilities that no data could inform, and such parameters cannot be estimated (Raue et al. 2009). Second, the division matches the epidemiology: about three quarters of malaria deaths in the African Region occur in children under five (World Health Organization 2025b), who have the least acquired immunity and the largest share of clinical infections (Langhorne et al. 2008; Doolan et al. 2009). Third, it matches how interventions are targeted and monitored: SMC is given to children aged 3 to 59 months and malaria vaccines to young children, and the national surveys report net use, testing of fever and care seeking for children under five (World Health Organization 2012; World Health Organization Regional Office for Africa 2024; Institut National de la Statistique and ICF 2020; U.S. President’s Malaria Initiative 2023). The five and over group combines school age children, who often have the highest prevalence of infection and contribute much of the infectious reservoir (Walldorf et al. 2015; Gonçalves et al. 2017), with adults, who have more immunity; the model gives the average of this group.

A susceptible person (*S*_*j*_) of age group *j* is infected at rate *λ*_*j*_(*t*) and enters the exposed compartment (*E*_*j*_), which they leave at rate *κ* with uncomplicated clinical malaria (*I*_*cj*_, probability *θ*_1*j*_), an asymptomatic infection detectable by microscopy or RDT (*I*_*aj*_, probability *θ*_2*j*_) or a submicroscopic infection (*I*_*upj*_, probability *θ*_3*j*_), with *θ*_2*j*_ = 2*θ*_3*j*_ (World Health Organization 2020). The probabilities *θ*_11_ and *θ*_12_ are estimated from the cases of each age group; this is how the model represents the higher share of clinical infection in young children. Untreated clinical malaria becomes asymptomatic at rate *v*_1_, asymptomatic infection becomes submicroscopic at rate *v*_2_, and submicroscopic infection clears at rate *v*_3_. A new bite can make an asymptomatic infection clinical, with probability *ψ*_2*j*_ = *θ*_1*j*_, that is as often as a new infection of a person of the same age, so that new bites rarely make the infections of older people clinical. A new bite also makes a submicroscopic infection patent (*ψ*_1_) or an uncomplicated case severe (*I*_*sj*_, probability *ψ*_3_, set to 1 because reported severe cases record admissions and are fitted with uncomplicated cases). Clinical cases seek care with probability *w* and are treated (*T*_*cj*_ and *T*_*sj*_) at rates *τ*_1_ and *τ*_2_; with *τ*_1_*w* = *v*_1_ about half of uncomplicated episodes are treated, between the 21% of febrile children who were tested and the 61% for whom care was sought (Institut National de la Statistique and ICF 2020).

Treated people recover at rate *re*_1_ or *re*_2_, where *e*_1_ and *e*_2_ are the treatment efficacies, and submicroscopic infections clear at rate *v*_3_; both then enter the recovered compartment *R*_*j*_, in which people are temporarily protected. This protection combines the prophylaxis that antimalarial drugs give for some weeks after treatment and the partial protection that follows the clearance of an infection. People of both age groups lose it at the same rate *γ*, on average after about one month (Section 2.3), and return to *S*_*j*_. While protected they can be infected again, at the reduced rate *π*_*j*_*λ*_*j*_, with the outcome probabilities of their age group. Because protection after an infection depends on acquired immunity, which is lower in young children (Langhorne et al. 2008; Doolan et al. 2009), the relative reinfection rate differs between the age groups: *π*_2_ = 0.5 for people aged five and over, the largest reduction in the probability of infection given by acquired immunity in the model of Griffin et al. (2014), and *π*_1_ = 0.75 for children under five, halfway between no reduction and that largest reduction. Values of *π*_1_ = 0.5 and *π*_1_ =1 (no protection against reinfection in children) were run as sensitivity analyses.

Births enter only *S*_1_, at rate *µN*_*h*_. At any time a share of the people in each compartment of the under five group moves to the same compartment of the five and over group at rate *δ*= 1/5 per year, so children keep their infection state when they turn five; the older group is filled only in this way. Every compartment loses people by death at rate *µ* = 0.036 per year, which reproduces the under five share of 15.3% (United Nations, Department of Economic and Social Affairs, Population Division 2024). Children are bitten less than older people; averaging the relation between age and biting of the Imperial College model over each group gives relative biting rates *ρ*_1_ = 0.444 and *ρ*_2_ = 1.100 (Griffin et al. 2010; Winskill et al. 2017). With *Φ*(*t*) of Equation 2, the forces of infection on people and mosquitoes are

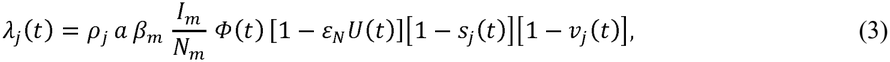

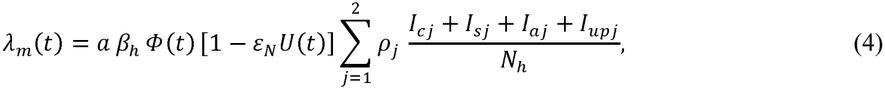

where *a* is the biting rate, *β*_*m*_ and *β*_*h*_ the transmission parameters, and the bracketed factors the protection given by nets, SMC and vaccines (Section 3), with *s*_2_ = *v*_2_ = 0. Writing *B*_1_ = µ*N*_*h*_ and *B*_2_ =0 for births and, for any compartment *X, A*_1_ (X) = −*δX*_1_ and *A*_2_ (*X*) = +*δX*_1_ for ageing, the human equations for *j* = 1,2 are

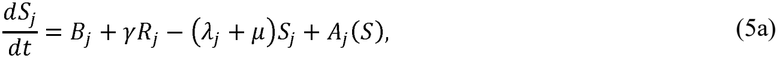

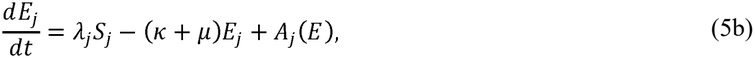

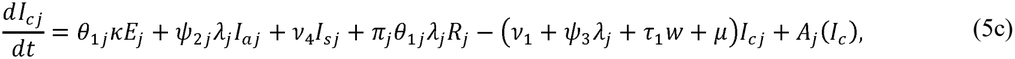

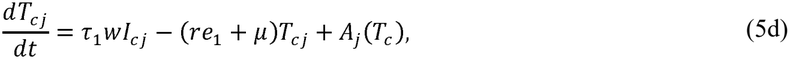

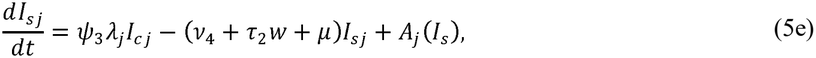

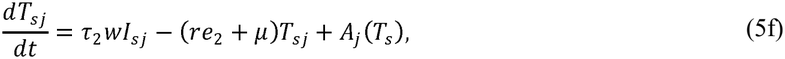

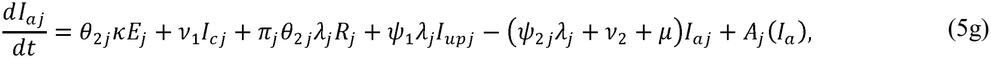

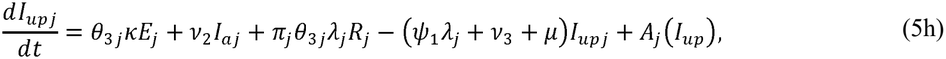

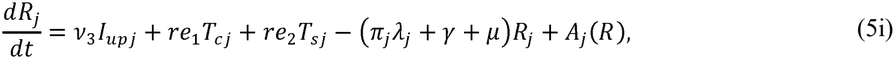

and the mosquito equations are

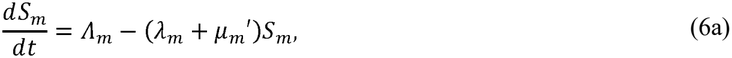

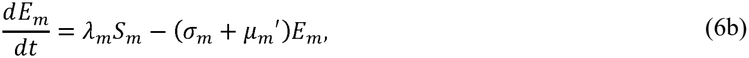

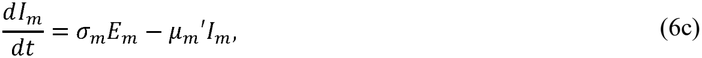

with *Λ*_*m*_ = *μ*_*m*_′*N*_*m*_. Every flow in these equations leaves one compartment and enters another: adding the 18 human equations, the ageing terms cancel and births *μN*_*h*_ equal deaths, so *dN*_*h*_*/dt= 0*, and adding the three mosquito equations gives *dN*_*m*_/*dt* = 0 (Section S1). Both populations are therefore constant, and we set *N*_*h*_ = *N*_*m*_ =1 so that every state is a share. The 21 equations per region were solved with the LSODA method, which switches automatically between methods for stiff and nonstiff problems (Petzold 1983), using deSolve in R (Soetaert et al. 2010).

### 2.3 Observation model and surveillance reporting adjustment

The reported counts of clinical malaria cases depend on care seeking, testing and the completeness of reporting as well as on the true number of clinical episodes, so they can be used to estimate the true number of episodes only once these steps are accounted for. We therefore linked the model to the data through an explicit observation model,

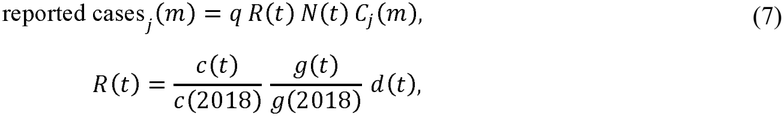

where *C*_*j*_(*m*) is the number of new clinical episodes per person in age group *j* in month *m* generated by the model, *N*(*t*) the regional population, *c*(*t*) the reporting completeness of health facilities (82% in 2018 to 91% in 2022), *g*(*t*) the share of febrile children who had a finger or heel stick (16% in 2014, 21% in 2018 and 27% in 2022) (U.S. President’s Malaria Initiative 2023), and *d* (*t*) the share of districts present in the extract for that month. An episode is recorded only if the patient reaches a facility, is tested and the facility reports, so the share recorded is the product of the probabilities of these steps, the same reasoning used to adjust reported cases in the World malaria report (Cibulskis et al. 2011; World Health Organization 2024b). Each step enters *R(t)* relative to its 2018 value, so *R*(2018)=1 and *q* is the share of episodes recorded in 2018, the year of the survey that gives its limits. The reporting index *R(t)* is taken entirely from these data; nationally it rose from 0.79 in 2015 to 1.41 from late 2022 (Figure S1). The only free reporting parameter is *q*, one constant per region, which lies between the share of febrile children who were tested (21%) and the value at which *qR*(*t*) reaches the share for whom care was sought (61%) (Institut National de la Statistique and ICF 2020).

### 2.4 Parameterization and initial conditions

Model parameters were divided into region-specific estimated quantities and parameters fixed from published evidence. Region-specific estimated quantities comprised the transmission level, seasonal transmission parameters, age-specific clinical probabilities and the baseline reporting fraction. Remaining transition, treatment, demographic, mosquito and protection parameters were fixed as specified in Supplementary Table S1.

The loss-of-protection rate was fixed at 0.03 per day after exploratory estimation showed that widely different durations of protection produced similar calibration fits. Values of 0.01 and 0.05 per day were considered in sensitivity analyses. A 30-year spin-up under January 2011 inputs preceded the historical calibration simulation. The model incorporated historical ITN use and SMC during this period.

### 2.5 Model calibration and parameter estimation

With two case series per region and two survey values, only parameters that map directly onto the data can be estimated (Raue et al. 2009). For each region we estimated the transmission parameter *β*_*h*_, which sets the level of transmission, the seasonal parameters *α*_1_, *ϕ*_1_, *α*_2_ and *ϕ*_2_, the clinical probabilities *θ*_11_ and *θ*_12_, and the reporting share *q*; all other parameters were fixed (Table S1). The rate of loss of protection *γ* was first estimated too, but values of 1/*γ* as different as 20 days and 10 years gave almost the same fit (Table S5), so the data do not determine it; it was fixed at 0.03 per day, the middle of the range 0.01 to 0.05 per day (Griffin et al. 2014), with 0.01 and 0.05 as sensitivity analyses. The model was fitted to the 236 monthly case counts of each region (118 months in each age group; log scale, standard deviation 0.2) and to the two survey prevalence in children averaged over the fieldwork periods (logit scale, standard deviation 0.1). The parameters were found by the Levenberg and Marquardt method for nonlinear least squares, with each parameter kept within its range (Moré 1978; Elzhov et al. 2023), from eleven starting points (six built from the rainfall fit, with clinical probabilities of children from 0.3 to 0.9, one with fixed seasonal values and four drawn at random within the ranges) and, for the sensitivity analyses, also from the estimates of the main analysis; at every step the model was solved as above. Nets and SMC were included at their historical levels (Section 3), after a 30 year run with the inputs of January 2011.

Approximate standard errors came from the Jacobian at the optimum. Monthly residuals that follow each other are correlated, and standard errors computed as if they were independent are then too small; the covariance matrix of each region was therefore multiplied by (1 + *r*)/(1 − *r*), where *r* is the lag one autocorrelation of its monthly case residuals (Bence 1995). This factor ranged from 3.5 to 14.9 across regions (Table S4). Parameters whose best value lay at the end of their range were held at that value. Two hundred parameter sets drawn from the resulting normal distribution gave the 95% uncertainty intervals (UI) of all projections.

### 2.6 Model fit, identifiability and validation

The calibrated model reproduces the level, the seasonality and most of the rise of reported cases in both age groups (Figures S3 to S5). Reported cases rose by 85% between 2015 and 2021; the model reproduces 72%, against 9% when reporting is held at its 2018 level, so most of the rise reflects more testing and more complete reporting rather than more transmission. The fit is closest in the South, the Littoral and the Centre (root mean square of the log residuals 0.15 to 0.20) and weakest in the Far North and the North (0.40 and 0.32), where the timing of the seasonal peaks is reproduced but not their variation in height from year to year. The model does not follow the fall in reported cases in 2023 and 2024 (per month, 16% fewer in 2024 than in 2022). Survey prevalence is matched within five percentage points for 16 of the 20 survey values (Figure S6); the exceptions are the South (surveys 33% and 46%, model 39%) and the Southwest (surveys 10% and 30%, model 18%). The residuals show no trend over time or with the fitted values apart from 2023 and 2024 (Figures S7 and S8). The clinical probability was much higher in children (*θ*_11_ from 0.17 to 0.95, above 0.5 in seven regions) than in people aged five and over (*θ*_12_ from 0.02 to 0.25). In three regions (Adamawa, the Centre and the North) the best fit was obtained with the reporting share equal to 0.21, the share of febrile children tested in 2018, and in six other regions with *q* equal to 0.43, at which *qR*(*t*) reaches the 61% taken for care; in these regions the survey, not the case counts, therefore sets the share of episodes recorded (Table S4). Transmission peaks in September in the Far North and the North, one month or less after the rainfall peak (August), whereas in the other eight regions the seasonal amplitude of transmission is small (*α*_1_ ≤ 0.12) and transmission continues all year, in line with their long or double rainy seasons (Figure S2).

These results show where the estimated ratio of asymptomatic to symptomatic infection is better supported. The ratio depends on the clinical probabilities *θ*_11_ and *θ*_12_, which are set by the case series of each age group, and on the total level of infection, which is set by the survey prevalence. It is therefore best supported where the model reproduces both the cases and the surveys closely, as in the Centre and the West. It is less certain in the Far North and the North, where the variation of the seasonal peaks is not reproduced, in the South and the Southwest, where the model lies between two survey values that differ widely, and wherever *q* lies at one of its limits (nine regions), because there the case counts inform the level of clinical incidence only through that limit. The 95% UI describe only the uncertainty of the estimated parameters, for a given model structure and given values of the fixed parameters; they allow for the correlation of the monthly residuals but stay narrow because each region contributes 236 monthly values. The sensitivity analyses on *γ* and *π*_1_, each with its own calibration, show the effect of two fixed parameters that the data cannot inform: the national ratio under current interventions in 2025 ranged from 107 to 113, against 106 in the main analysis and within its 95% UI, and the ratio of single regions changed by up to 103% (Tables S6 and S7), the largest changes being in the Littoral and the North, where the estimated clinical probability of children changed most between the analyses (*θ*_11_ from 0.62 to 0.95 and 0.42 to 0.72). The order of the regions changed in some analyses (rank correlation with the main analysis as low as 0.88), so differences between regions should be read with caution.

The comparisons above assess in-sample calibration performance. Because both the monthly case counts and survey prevalence observations were used for parameter estimation, they do not constitute independent out-of-sample predictive validation. No separate predictive validation dataset or holdout procedure is documented in the source manuscript.

### 2.7 Incorporation of malaria control interventions

Malaria control interventions were incorporated into the transmission model according to their principal mechanisms of action. Insecticide-treated nets (ITNs) reduced human exposure to infectious mosquito bites, indoor residual spraying (IRS) increased mosquito mortality, seasonal malaria chemoprevention (SMC) and malaria vaccination reduced infection risk among eligible children, and case management affected the progression and duration of clinical infection. Intervention effects were represented through changes to the relevant transmission or disease-progression parameters rather than through direct adjustments to predicted case counts.

#### Insecticide-treated nets

ITNs were represented as a reduction in effective mosquito biting, determined by the proportion of the population using a net and the protection associated with the net product. The resulting protective factor was applied to the forces of infection governing transmission from mosquitoes to humans and from humans to mosquitoes. This formulation allowed net use to influence both the acquisition of infection and onward transmission. Product-specific protective effects were used to distinguish standard pyrethroid-treated nets from nets incorporating piperonyl butoxide (PBO) or dual active ingredients (Pryce et al. 2018; Mosha et al. 2022; World Health Organization 2023).

Historical ITN use was informed by national survey estimates of the proportion of children younger than five years who slept under an ITN. The proportions were 21% in 2011, 55% in 2014, 60% in 2018 and 58% in 2022. Coverage was interpolated between survey years and maintained at the 2022 value thereafter. Because corresponding historical estimates were not available for every region, the same national coverage trajectory was applied across the ten regions. Standard pyrethroid-treated nets were assumed during the historical calibration period (U.S. President’s Malaria Initiative 2023; Pryce et al. 2018).

#### Seasonal malaria chemoprevention

SMC was represented as a temporary reduction in susceptibility to infection among eligible children aged 3–59 months during the months in which preventive treatment was administered. Its effect depended on the assumed protective efficacy, programme coverage and proportion of the under-five population eligible for treatment. The eligible fraction was represented as 57/60 of the younger age group.

Historical SMC implementation was restricted to the North and Far North regions, beginning in 2016. Four monthly treatment cycles were represented from July to October, corresponding to the principal seasonal transmission period. The primary historical parameterization assumed a coverage level of 96.1% and protective efficacy of 0.74. The coverage value was based on information reported for 2023 and was applied retrospectively to earlier implementation years because comparable annual estimates were not available (Meremikwu et al. 2012; SMC Alliance 2024).

#### Indoor residual spraying

IRS was incorporated through an increase in the mortality rate of mosquitoes. The additional mortality depended on the proportion of houses or structures effectively sprayed and an assumed intervention-associated mortality increment of 1/15 per day at full coverage. By reducing mosquito survival, IRS influenced the proportion of mosquitoes surviving long enough to become infectious. IRS was not included as a large-scale historical intervention during calibration because the original study did not identify sustained implementation at scale in Cameroon. Its potential effects were evaluated through prospective scenarios (World Health Organization Regional Office for Africa 2007; U.S. President’s Malaria Initiative 2023).

#### Malaria vaccination

The RTS,S and R21 malaria vaccines were represented as reductions in infection risk among eligible children aged 6–59 months. The intervention effect was determined by vaccine efficacy, coverage and the proportion of the under-five population eligible for vaccination, represented as 54/60. The assumed efficacies were 0.36 for RTS,S and 0.75 for R21, based on the studies cited in the original model parameterization (RTS,S Clinical Trials Partnership 2015; Datoo et al. 2024).

RTS,S vaccination was introduced in Cameroon in January 2024 in 42 of 206 health districts. However, the original model incorporated vaccination effects from 2025 rather than explicitly representing the limited rollout during 2024. The reference projection included the estimated reach of the initial vaccination programme, while alternative scenarios evaluated expanded vaccination coverage. This treatment of the initial rollout was retained as a modelling assumption rather than interpreted as a complete reconstruction of vaccination implementation during 2024 (World Health Organization Regional Office for Africa 2024; Gavi, the Vaccine Alliance 2025).

#### Malaria case management

Case management was represented through the movement of symptomatic individuals into treatment compartments and their subsequent recovery. Treatment-seeking probabilities, treatment rates and drug efficacy determined the duration of treated infections and their progression to recovery. We maintained the historical case-management parameters during calibration and in the prospective reference scenario. This allowed the effects of additional preventive interventions to be evaluated against a common treatment background (Institut National de la Statistique and ICF 2020).

Intermittent preventive treatment in pregnancy was not explicitly represented because pregnant women were included within the population aged five years and older rather than modelled as a separate group. Consequently, the model did not estimate pregnancy-specific intervention effects.

Historical ITN use, SMC and case-management assumptions were incorporated during model calibration, as detailed in Supplementary Table S2. Prospective interventions were introduced by modifying the corresponding coverage, efficacy or mosquito mortality parameters while retaining the calibrated transmission structure. The definitions and combinations of interventions evaluated between 2025 and 2030 are presented in Section 2.8.

### 2.8 Intervention Scenarios (2025–2030)

The calibrated transmission models were used to evaluate alternative malaria control strategies from 2025 to 2030. Each scenario continued from the epidemiological state reached at the end of 2024. Intervention coverage and effectiveness were modified according to the scenario definitions, while calibrated regional transmission parameters and the model structure were retained. Unless otherwise stated, each scenario changed only the interventions specified relative to the current-interventions reference.

#### Reference scenarios

The primary reference, termed current interventions, retained standard pyrethroid-treated nets at 58% use, existing seasonal malaria chemoprevention (SMC) in the North and Far North, RTS,S vaccination at its estimated initial programme reach, and the case-management assumptions used during calibration. The treatment-only reference removed ITNs, SMC and vaccination while retaining case management. A separate no-SMC comparator retained other current interventions but removed SMC. These comparators served different analytical purposes and were not treated as interchangeable.a

#### Alternative insecticide-treated net products

Four net products were evaluated at 70% coverage and 80% use among those covered, corresponding to 56% effective net use. The products comprised two piperonyl butoxide (PBO) nets (PermaNet 3.0 and Olyset Plus) and two dual-active-ingredient nets (Interceptor G2 and MAGNet). The assumed reductions in biting were 52% for the PBO products, 58% for Interceptor G2 and 55% for MAGNet, compared with 45% for standard pyrethroid-treated nets (Mosha et al. 2022; Tchouakui et al. 2023; World Health Organization 2023).

#### ITN coverage scale-up

Two scenarios increased coverage with dual-active-ingredient nets. The first assumed 80% coverage and 85% use (68% effective use); the second assumed 95% coverage and 90% use (approximately 86% effective use). These scenarios distinguished improvements associated with net product effectiveness from those associated with greater population use.

#### Seasonal malaria chemoprevention

Six SMC configurations were evaluated in the North and Far North. Three maintained four monthly cycles from July to October at nominal coverage of 50%, 75% or 90%. Two extended the schedule to five cycles (June–October) or six cycles (May–October), each at 75% coverage. The sixth provided two cycles, in July and September, at 75% coverage. Assumed efficacy was 0.75 for the monthly configurations and 0.65 for the two-cycle configuration. An adherence factor of 0.85 was applied to scenario coverage, and these configurations were compared against the no-SMC reference. An additional combination scenario extended the existing programme to five cycles while otherwise retaining current-intervention assumptions.

#### Malaria vaccination

RTS,S and R21 were evaluated separately at 60% coverage among children aged 6–59 months across all ten regions. Assumed vaccine efficacies were 36% for RTS,S and 75% for R21 (RTS,S Clinical Trials Partnership 2015; Datoo et al. 2024). The specified vaccine effects increased linearly over two years. Both scenarios were compared with current interventions, which retained the estimated initial RTS,S programme reach.

#### Indoor residual spraying

The IRS scenario assumed coverage of 70% of houses and 90% of structures in use. IRS increased mosquito mortality according to the mechanism described in Section 2.7, while other current-intervention assumptions were maintained.

#### Combined strategies

Three combined scenarios paired ITN scale-up to 80% coverage with R21 vaccination at 60% coverage, five SMC cycles, or IRS, respectively. The full package combined all four components: ITN scale-up to 80%, R21 vaccination at 60%, five SMC cycles in the North and Far North, and IRS. The same component assumptions were retained when interventions were combined.

All scenarios were simulated separately for the ten regions and aggregated using regional population weights to obtain national estimates. Comparisons with current interventions quantified the additional effects of intervention scale-up beyond measures already represented in the reference. Outcome definitions are given in Section 2.9.

### 2.9 Outcome measures

The principal outcome was the ratio of prevalent asymptomatic or submicroscopic infections to prevalent symptomatic infections, calculated separately for children younger than five years and individuals aged five years and older. The numerator included individuals in the asymptomatic and submicroscopic infection compartments. The denominator included all individuals with symptomatic infection, whether untreated or receiving treatment. Treated symptomatic individuals were retained in the denominator because they remain infected while treatment acts. The ratio was calculated from the corresponding model compartment populations and averaged over each calendar year.

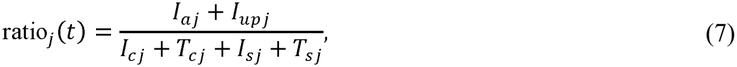

The ratio is a measure of the relative sizes of infection states at a given time, not the ratio of incident asymptomatic to symptomatic infections. In particular, a large prevalence ratio may arise because asymptomatic and submicroscopic infections persist longer than symptomatic episodes. Changes in this ratio may reflect changes in the symptomatic denominator, the asymptomatic numerator, or both. Therefore, an increase in the ratio under an intervention does not, by itself, establish an increase in the absolute number of asymptomatic infections or their contribution to mosquito infection.

Additional outcomes were the annual and cumulative incidence of clinical malaria episodes per 1,000 population, the incidence of newly acquired infections without symptoms per 1,000 population, and the number and percentage of clinical episodes averted by an intervention relative to the specified comparator. For each region and age group, model-generated episodes were converted to rates using the corresponding population denominator. Cumulative incidence and cumulative episodes averted were evaluated over 2025–2030. Relative reductions were calculated by comparing the cumulative number of clinical episodes under the intervention scenario with the cumulative number under current interventions, except where a scenario-specific comparator was explicitly defined, such as the no-SMC comparison.

National estimates were obtained by aggregating the regional model outputs using regional population weights. Age-specific national ratios were based on the aggregated numbers of infected individuals in the numerator and denominator, rather than on an unweighted average of regional ratios. The same principle was applied when combining age groups to obtain all-age estimates. Regional and national results were reported for the calibrated parameter estimates, together with 95% uncertainty intervals as described in Section 2.10. Detailed outcomes by region, scenario and year are provided in the supplementary tables.

Programme costs were not included in these epidemiological outcomes; the original manuscript states that costs were considered separately in a companion cost-effectiveness analysis.

### 2.10 Uncertainty quantification and sensitivity analysis

Uncertainty in the projected outcomes was assessed using an approximation to the sampling uncertainty of the region-specific calibrated parameters. After nonlinear least-squares optimization, approximate parameter standard errors and covariance matrices were obtained from the Jacobian of the calibration residuals evaluated at the optimum. Because monthly surveillance residuals were serially correlated, the covariance matrix was inflated to account for lag-one autocorrelation, following the adjustment described by Bence (1995). The resulting regional inflation factors ranged from 3.5 to 14.9 (Supplementary Table S4).

For parameters whose optimum occurred at an imposed estimation boundary, the parameter was held at that boundary value during uncertainty propagation. For each region, 200 parameter sets were drawn from the multivariate normal approximation defined by the adjusted covariance matrix. The calibrated model was simulated under each intervention scenario for these parameter sets, and the resulting distributions were used to construct the reported 95% uncertainty intervals for clinical episodes, episodes averted and the asymptomatic-to-symptomatic prevalence ratio.

These intervals describe uncertainty associated with the estimated parameters under the specified model structure, fixed biological parameters, observation model and intervention assumptions. They do not include uncertainty in model structure, historical intervention coverage, vaccine or net effectiveness, or the externally specified surveillance reporting index. The normal approximation may also underrepresent uncertainty when parameters are poorly identified or lie at imposed boundaries. Consequently, the reported intervals should not be interpreted as comprehensive predictive intervals.

To examine sensitivity to fixed parameters that were weakly informed by the calibration data, alternative assumptions were evaluated for the rate of loss of temporary protection and the relative reinfection rate of recovered children. The protection-loss rate was varied from the primary value of 0.03 per day to 0.01 and 0.05 per day. Each sensitivity analysis was recalibrated rather than applying alternative parameter values only after fitting. Outcomes were then compared with the primary analysis, including the national and regional asymptomatic-to-symptomatic ratios and projected reductions in clinical episodes (Supplementary Tables S5–S7).

The sensitivity analyses were used to assess the robustness of principal conclusions and to identify regions in which estimated reservoir size or regional rankings depended strongly on fixed assumptions. Because the analyses varied selected parameters rather than all plausible sources of uncertainty, they were interpreted as targeted robustness checks rather than a comprehensive global sensitivity analysis.

### 2.11 Computational implementation and reproducibility

The transmission model was implemented as a system of 21 ordinary differential equations for each region, comprising nine human compartments in each of two age groups and three mosquito compartments. The equations were solved numerically using the LSODA integration algorithm through the R package deSolve, with the right-hand side implemented in compiled C code to support repeated simulation during parameter estimation (Petzold 1983; Soetaert et al. 2010). LSODA automatically switches between integration methods suitable for stiff and non-stiff systems, accommodating the different timescales of malaria treatment, infection progression, mosquito dynamics and human ageing.

Parameter estimation used constrained nonlinear least squares with the Levenberg–Marquardt algorithm, implemented using the R package minpack.lm (Moré 1978; Elzhov et al. 2023). Each evaluation of the calibration objective required numerical integration of the regional transmission model, extraction of monthly model-generated clinical episodes, and calculation of model prevalence over the corresponding survey fieldwork periods. The optimization was repeated from eleven starting configurations per region, as described in Section 2.5.

The supplementary material provides the full differential-equation system (Section S1), model assumptions (Section S2), parameter definitions and sources (Table S1), historical intervention inputs (Table S2), calibration and sensitivity summaries (Tables S4–S7), and additional regional scenario outputs and diagnostic figures. Numerical-solver checks reported in Supplementary Section S1 compared the LSODA solutions with alternative stiff and explicit integration methods. The supplementary material also describes checks of the model’s constant-population formulation.

## 3. Results

### 3.1 Calibration performance and regional transmission dynamics

The calibrated model reproduced the general magnitude and seasonal pattern of reported clinical malaria in both age groups, although the quality of fit differed among regions (Supplementary Figures S3–S5). The root mean square error (RMSE) of logarithmic monthly case residuals was approximately 0.15–0.20 in the South, Littoral and Centre, compared with 0.32 in the North and 0.40 in the Far North. In the two northern regions, the model captured the timing of seasonal peaks more successfully than their year-to-year variation in magnitude.

Reported cases increased by 85% between 2015 and 2021. The calibrated model reproduced an increase of 72%, whereas a counterfactual calculation holding the reporting index at its 2018 level reproduced only 9%. Within the specified observation model, this contrast indicates that changes in testing and reporting completeness accounted for a substantial part of the observed increase; it does not independently establish the true contribution of surveillance improvements. The model did not reproduce the observed reduction in reported cases in 2023–2024; monthly reported cases were 16% lower in 2024 than in 2022.

Predicted RDT prevalence was within five percentage points of the observed value for 16 of the 20 regional survey targets (Supplementary Figure S6). Larger discrepancies occurred in the South, where the two observed prevalence were 33% and 46% against a model estimate of approximately 39%, and in the Southwest, where observed prevalence were 10% and 30% against approximately 18% predicted. Residual plots revealed no consistent overall trend apart from discrepancies concentrated in 2023–2024 (Supplementary Figures S7 and S8).

Estimated probabilities of developing clinical infection were higher in children younger than five years (range 0.17– 0.95) than in people aged five years and older (0.02–0.25). In three regions Adamawa, Centre and North, the fitted baseline reporting fraction reached its lower bound of 0.21; in six other regions it reached the upper bound of 0.43. Thus, in nine regions, this parameter was constrained by the imposed limits, an important qualification for the interpretation of absolute clinical incidence and infection-reservoir estimates. Transmission peaked in September in the North and Far North, close to the August rainfall maximum, whereas the remaining regions showed weaker seasonality and more persistent year-round transmission (Supplementary Figure S2).

### 3.2 Baseline clinical burden and asymptomatic reservoir

Under current interventions, the model projected 393 clinical malaria episodes per 1,000 people in 2025 (95% UI 345– 410). The corresponding estimates were 815 per 1,000 among children younger than five years and 316 per 1,000 among those aged five years and older (Supplementary Table S8). Across 2025–2030, cumulative clinical episodes per 1,000 were highest in Adamawa (3,385), Southwest (3,096) and North (3,028), and lowest in West (1,051), South (1,087) and Northwest (1,751) (Figure 2A).

**Figure 2.**
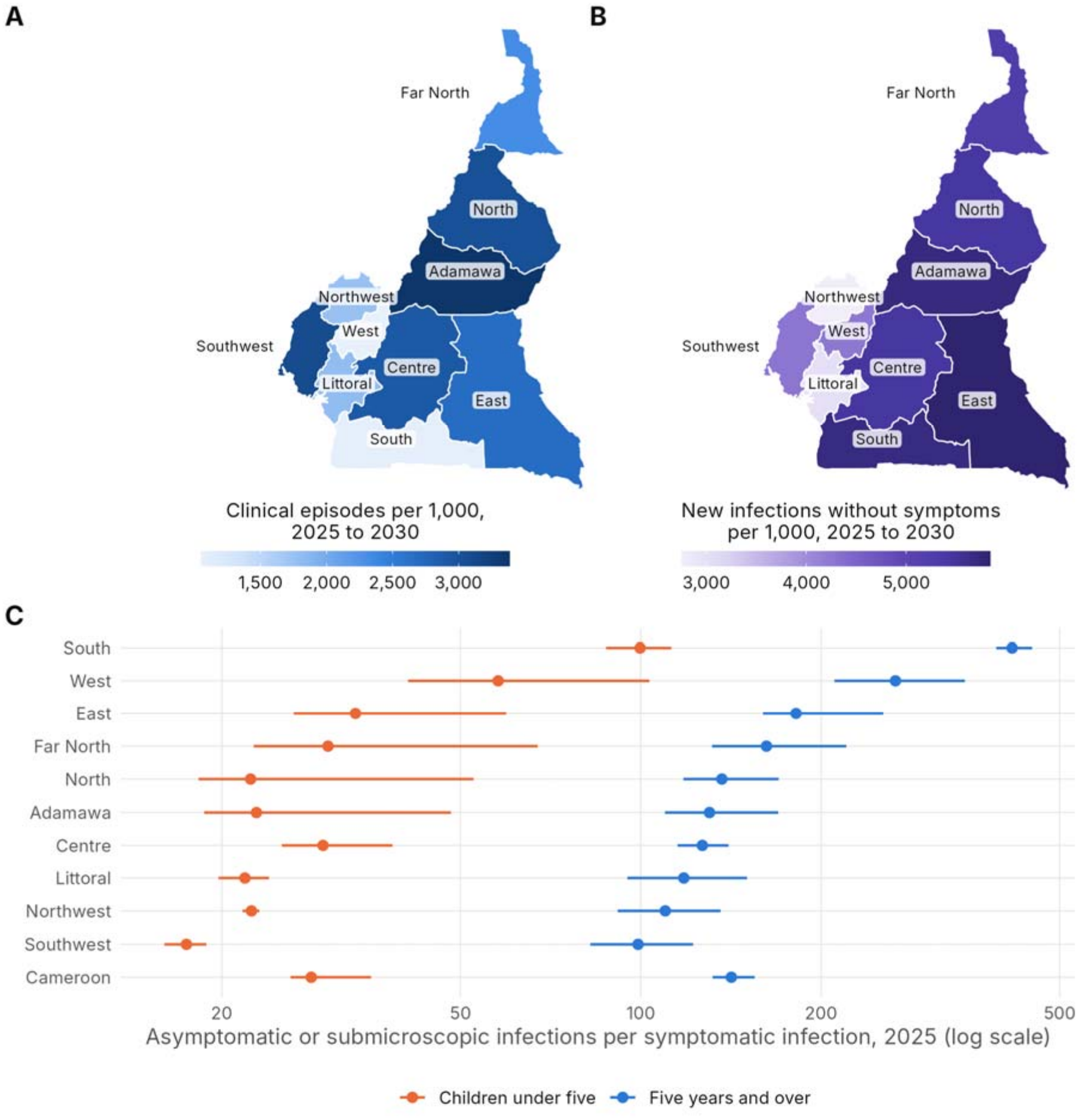
Current interventions: (A) cumulative clinical episodes and (B) new infections without symptoms per 1,000, 2025–2030; (C) asymptomatic or submicroscopic infections per symptomatic infection in 2025, by age group, with 95% UI.

The geographical distribution of new infections without symptoms differed from that of clinical episodes. The highest cumulative incidence of new infections without symptoms was projected in the East (5,839 per 1,000), Adamawa (5,713) and South (5,695) (Figure 2B). The South therefore combined a relatively low clinical burden with a comparatively large number of infections without symptoms, illustrating how clinical case counts alone may rank regions differently from indicators of the wider infection burden.

In 2025, the estimated national prevalence ratio was 106 asymptomatic or submicroscopic infections for every symptomatic infection (95% UI 101–117). The age-specific ratios were 28.2 (95% UI 26.0–35.5) in children younger than five years and approximately 142 (95% UI 132–155) in the older age group. People aged five years and older accounted for 92% of all prevalent asymptomatic infections, whereas children younger than five years represented approximately 15% of the population but 32% of clinical episodes (Supplementary Table S8). The age-specific ratio ranged across regions from approximately 17 to 100 in children and from 99 to 416 in older individuals (Supplementary Table S11). These are ratios of prevalent infection states, not ratios of new infections or infectiousness.

### 3.3 Effectiveness of alternative insecticide-treated net products

At 70% net coverage and 80% use, equivalent to 56% effective use, both PBO-treated products (PermaNet 3.0 and Olyset Plus) reduced cumulative clinical episodes by 8.7% (95% UI 8.5–9.2) relative to current interventions. The corresponding reductions were 13.4% (95% UI 13.1–14.3) for MAGNet and 18.1% (95% UI 17.6–19.2) for Interceptor G2 (Figure 3; Table 2). Because effective net use was close to the 58% assumed for standard nets in the reference scenario, differences between products were driven primarily by the modelled protection against mosquito bites rather than by increased coverage.

**Table 1.** Intervention scenarios evaluated for 2025–2030.

| Scenario | Implementation assumption |
|---|---|
| Current interventions | Standard ITNs at 58% use; existing SMC; initial RTS,S reach; case management |
| Treatment only | No ITNs, SMC or vaccination; case management retained |
| No SMC | Current interventions excluding SMC |
| PBO nets | PermaNet 3.0 or Olyset Plus; 70% coverage × 80% use = 56% |
| Dual-active-ingredient nets | Interceptor G2 or MAGNet; 56% effective net use |
| ITN scale-up (80%) | 80% coverage × 85% use = 68% |
| ITN scale-up (95%) | 95% coverage × 90% use ≈ 86% |
| SMC alternatives | Four cycles at 50%, 75% or 90%; five/six cycles at 75%; two cycles at 75% |
| SMC five-cycle extension | June–October, North and Far North |
| RTS,S or R21 | 60% coverage among children aged 6–59 months |
| IRS | 70% of houses; 90% of structures in use |
| ITN + R21 | 80% ITN coverage plus R21 at 60% |
| ITN + SMC | 80% ITN coverage plus five SMC cycles |
| ITN + IRS | 80% ITN coverage plus IRS |
| Full package | 80% ITN coverage, R21, five SMC cycles and IRS |

**Table 2.** Projected effects of alternative ITN products across ten regions, 2025–2030 (95% UI).

| **Net product** | **Reduction in clinical episodes** | **Episodes averted per 1,000** | **Ratio <5 years, 2030** | **Ratio ≥5 years, 2030** |
|---|---|---|---|---|
| **Standard nets (reference)** | Reference | Reference | 28.1 (25.9–35.4) | 141.6 (131.8–154.9) |
| **PermaNet 3.0 (PBO)** | 8.7% (8.5–9.2) | 204 (185–215) | 29.2 (26.9–37.0) | 151.7 (141.3–166.2) |
| **Olyset Plus (PBO)** | 8.7% (8.5–9.2) | 204 (185–215) | 29.2 (26.9–37.0) | 151.7 (141.3–166.2) |
| **Interceptor G2 (dual AI)** | 18.1% (17.6–19.2) | 426 (384–447) | 30.5 (28.1–39.0) | 164.1 (152.8–180.1) |
| **MAGNet (dual AI)** | 13.4% (13.1–14.3) | 316 (285–332) | 29.9 (27.5–38.0) | 157.7 (147.0–173.0) |

**Figure 3.**
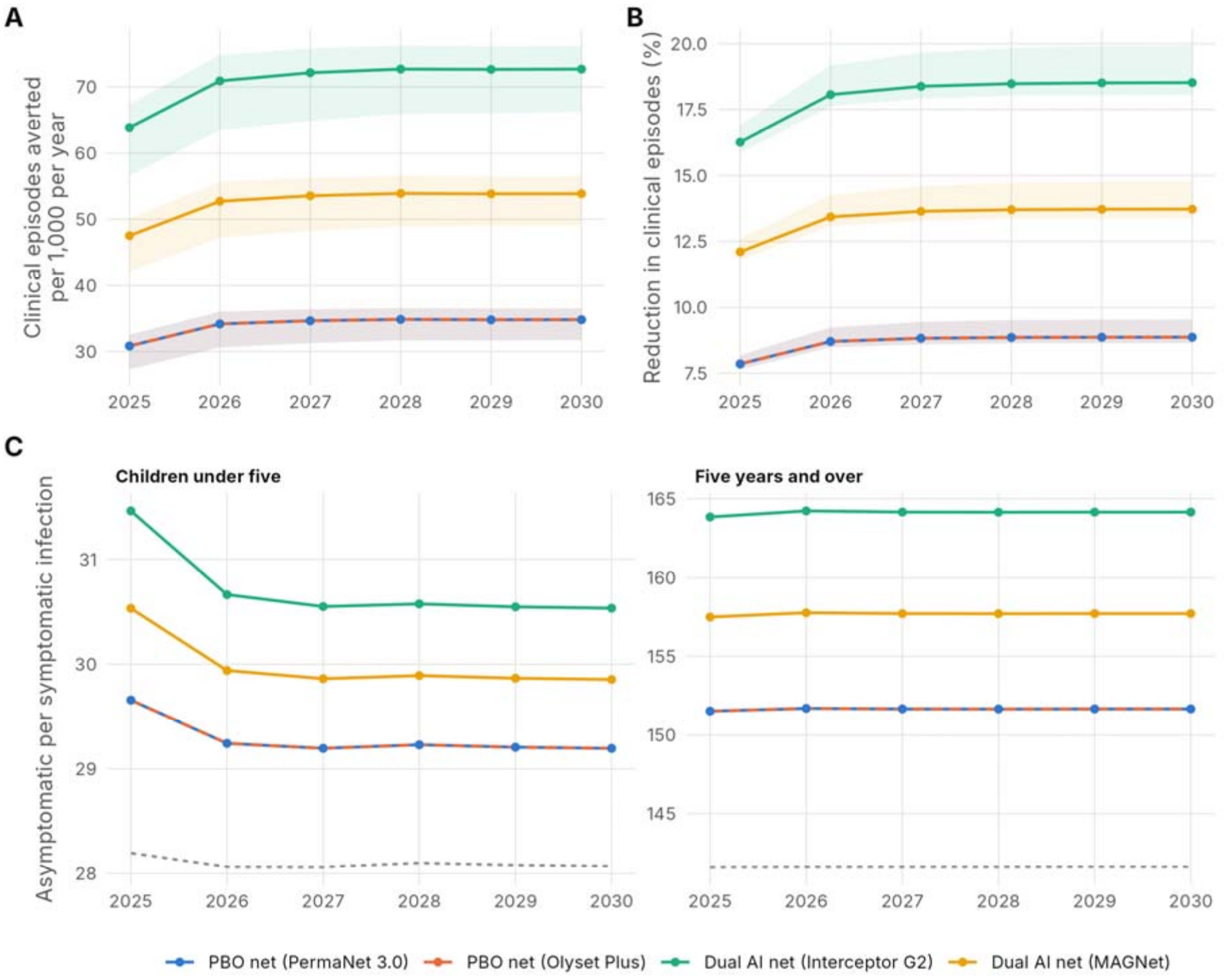
Alternative ITN products: (A) annual clinical episodes averted per 1,000; (B) cumulative reduction in clinical episodes with 95% UI; (C) age-specific asymptomatic-to-symptomatic prevalence ratio. The two PBO products overlap because identical efficacy assumptions were used.

The projected effect of the alternative products developed during the initial simulation period and was subsequently maintained. Reductions were generally larger in regions with lower baseline transmission (Figures 6 and S9). Nevertheless, a substantial asymptomatic reservoir remained. With Interceptor G2, the prevalence ratio in 2030 was 30.5 (95% UI 28.1–39.0) among children and 164.1 (95% UI 152.8–180.1) among older individuals, compared with 28.1 and 141.6, respectively, under current interventions. This rise in the ratio should not be interpreted as evidence that the absolute number of asymptomatic infections increased.

### 3.4 Effect of increasing ITN coverage

Increasing coverage of dual-active-ingredient nets produced larger projected reductions in clinical episodes than changing net product alone. With 80% coverage and 85% use (68% effective use), the national reduction over 2025– 2030 was 36.5% (95% UI 35.7–38.7). Raising coverage to 95% and use to 90% (approximately 86% effective use) increased the reduction to 60.1% (95% UI 58.7–63.4) (Supplementary Table S10).

The 80% and 95% coverage scenarios yielded cumulative clinical incidence of approximately 1,496 and 941 episodes per 1,000, respectively, compared with the reference estimate of approximately 2,355 per 1,000 implied by the scenario comparisons. In 2030, the national asymptomatic-to-symptomatic prevalence ratio increased to 143.3 (95% UI 135.8– 159.6) under the 80% scenario and 188.2 (95% UI 178.0–213.0) under the 95% scenario. The contrast indicates that both net efficacy and effective population use influence the projected reduction in clinical disease.

### 3.5 Seasonal malaria chemoprevention effectiveness

In the North and Far North, four monthly SMC cycles from July to October reduced clinical episodes among children younger than five years by 16% (95% UI 15–17), 24% (95% UI 23–26) and 29% (95% UI 27–31) at nominal programme coverages of 50%, 75% and 90%, respectively, relative to the no-SMC comparator (Figure 4). At 75% coverage, extending delivery to five or six monthly cycles produced reductions of 26% and 27%, respectively. Two cycles administered in July and September reduced clinical episodes by approximately 10%.

**Figure 4.**
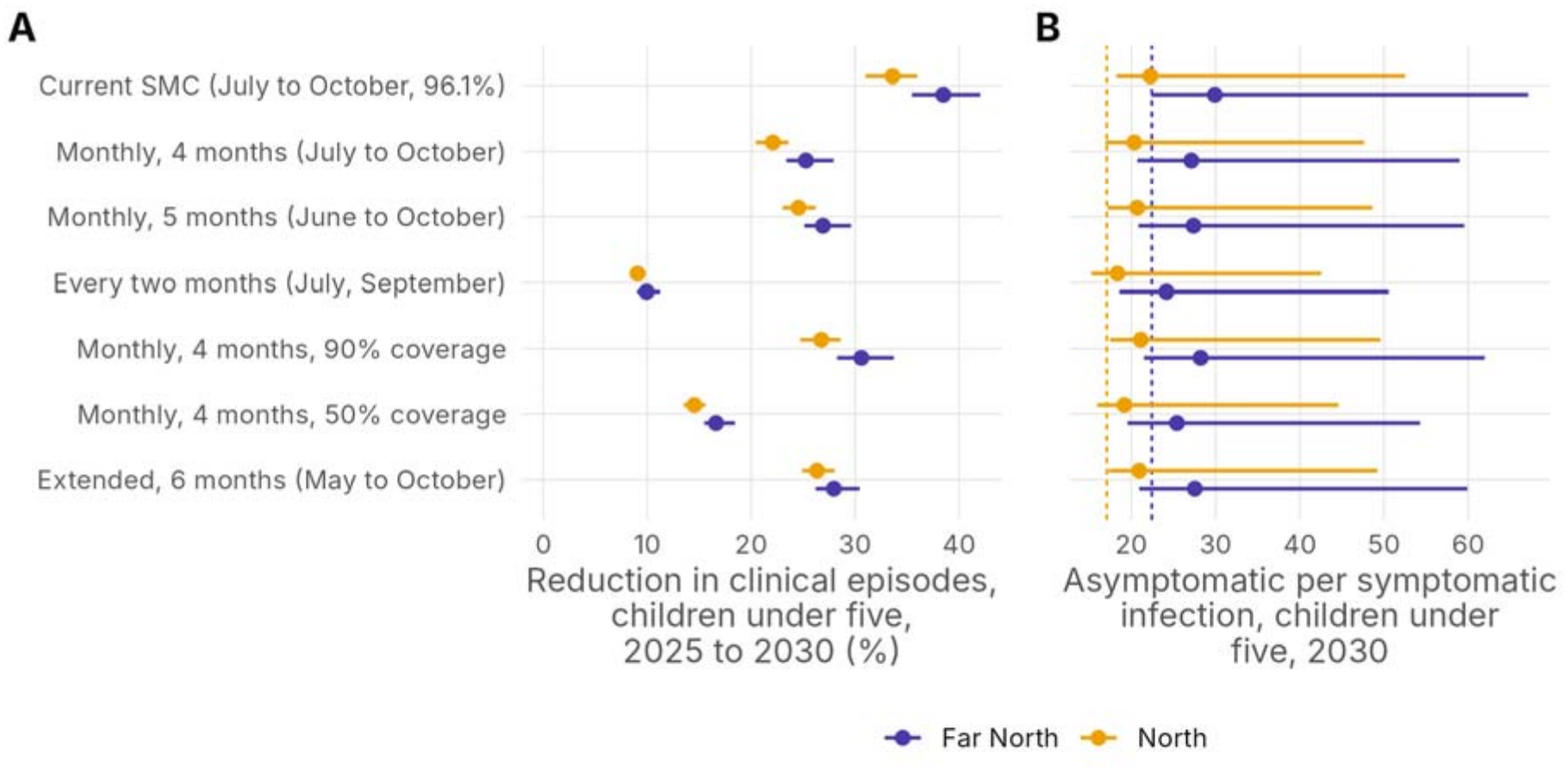
SMC in North and Far North versus no SMC: (A) reduction in clinical episodes among children younger than five years; (B) prevalence ratio in 2030, with 95% UI.

The historical SMC configuration, represented using 96.1% coverage for four monthly cycles, was associated with a larger projected reduction of 36% (95% UI 34–39) than any of the alternative configurations with 75% nominal coverage. In this comparison, achieving high coverage and adherence had a greater modelled effect than extending the number of cycles at lower coverage. The asymptomatic-to-symptomatic prevalence ratio among children increased from 20.0 without SMC to 24.9 with four monthly cycles at 90% coverage in 2030 (Supplementary Table S9).

In a separate scenario retaining current interventions, extending existing SMC delivery to five cycles yielded only a 0.5% (95% UI 0.4–0.6) reduction in clinical episodes nationally (Supplementary Table S10). This national effect is small partly because SMC was applied only in the North and Far North and only to eligible children.

### 3.6 Effects of RTS,S and R21 vaccination

At 60% vaccination coverage among eligible children, R21 reduced cumulative clinical episodes in children younger than five years by 30.3% (95% UI 30.2–30.6), compared with 13.1% (95% UI 13.1–13.3) for RTS,S over 2025–2030 (Figure 5A). The estimated regional reductions were approximately 30–32% for R21 and 13–14% for RTS,S. These differences reflect the vaccine efficacy assumptions used in the simulations and should not be interpreted as results from a direct comparative effectiveness trial.

**Figure 5.**
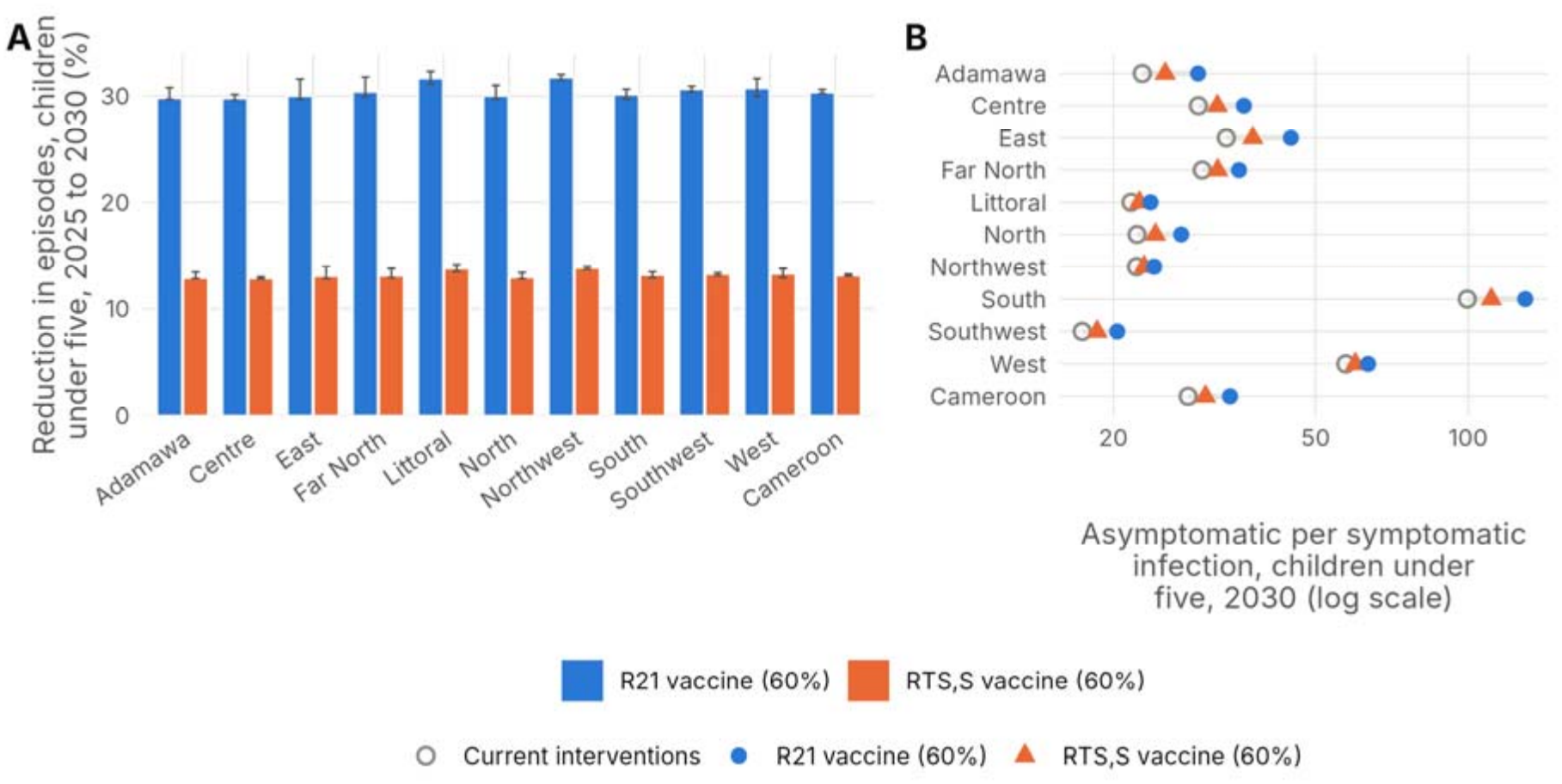
R21 and RTS,S at 60% coverage: (A) reduction in clinical episodes among children younger than five years, 2025–2030; (B) asymptomatic-to-symptomatic prevalence ratio among children in 2030.

Because vaccination was restricted to children, the corresponding national reductions across all ages were smaller: 10.0% (95% UI 9.3–10.3) for R21 and 4.3% (95% UI 4.0–4.5) for RTS,S (Supplementary Table S10). In 2030, the prevalence ratio among children was 33.9 (95% UI 31.0–43.7) under R21, compared with 28.1 (95% UI 25.9–35.4) under current interventions. The greater reduction in symptomatic episodes than in the stock of asymptomatic infections contributed to this difference in the ratio.

### 3.7 IRS and combined intervention strategies

IRS alone reduced cumulative clinical episodes nationally by 39.0% (95% UI 37.9–41.5) relative to current interventions (Supplementary Table S10). Combining IRS with 80% ITN coverage increased the reduction to 63.4% (95% UI 61.8– 66.8). By comparison, combining 80% ITN coverage with R21 vaccination produced a reduction of 43.1% (95% UI 42.1–44.7), while combining ITN scale-up with the five-cycle SMC extension produced a reduction of 36.9% (95% UI 35.9–39.0).

The full package—80% ITN coverage, R21 vaccination, five SMC cycles in the two northern regions and IRS— produced the largest projected reduction in clinical episodes: 67.5% nationally (95% UI 65.9–70.3). Regional reductions ranged from approximately 57% in the East to 85% in the Northwest (Figure 6). The full package reduced cumulative clinical incidence to 767 episodes per 1,000 (95% UI 645–803), compared with 863 per 1,000 (95% UI 719–898) under the ITN-plus-IRS combination.

**Figure 6.**
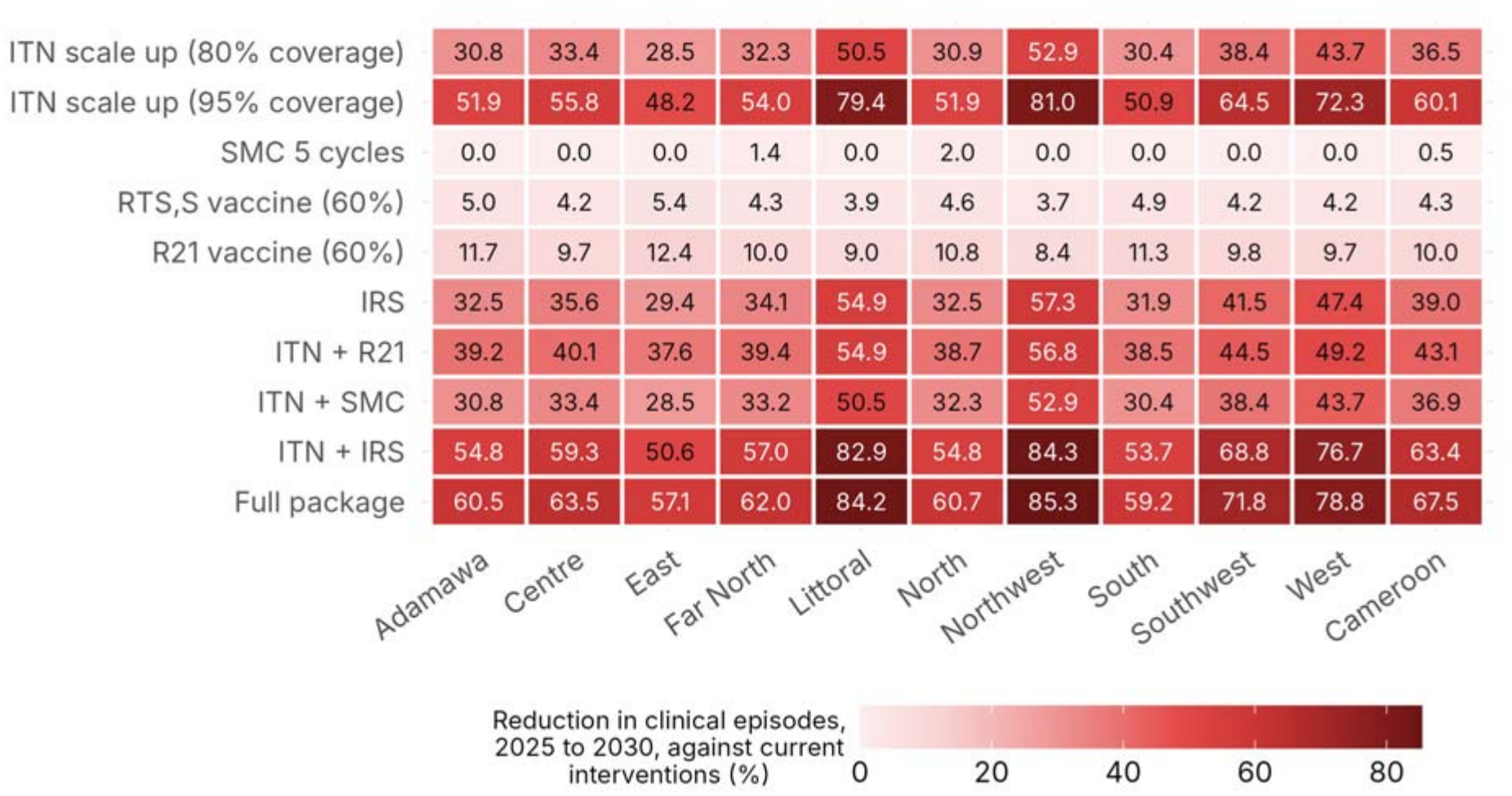
Reduction in clinical episodes by region and intervention package, 2025–2030, relative to current interventions. Regional changes in the prevalence ratio are shown in Supplementary Figure S12.

The additional reduction achieved by the full package relative to ITN plus IRS was smaller than the benefit associated with introducing vector control at scale. This pattern is consistent with diminishing incremental gains when multiple interventions act on overlapping pathways in the same transmission model. In the treatment-only scenario, removing the preventive measures already included in the reference increased cumulative clinical episodes by approximately 95%, underscoring the importance of the modelled existing interventions (Supplementary Table S10).

### 3.8 Changes in the asymptomatic-to-symptomatic infection ratio

Across the intervention scenarios, reductions in clinical malaria were accompanied by increases in the ratio of prevalent asymptomatic or submicroscopic infections to prevalent symptomatic infections (Figure 7). Under current interventions, the national ratio remained approximately 106 in 2025 and 2030. Under the full package, the national ratio reached 222.4 in 2030 (95% UI 209.2–250.7), approximately 2.1 times the current-interventions value (Supplementary Tables S10 and S12).

**Figure 7.**
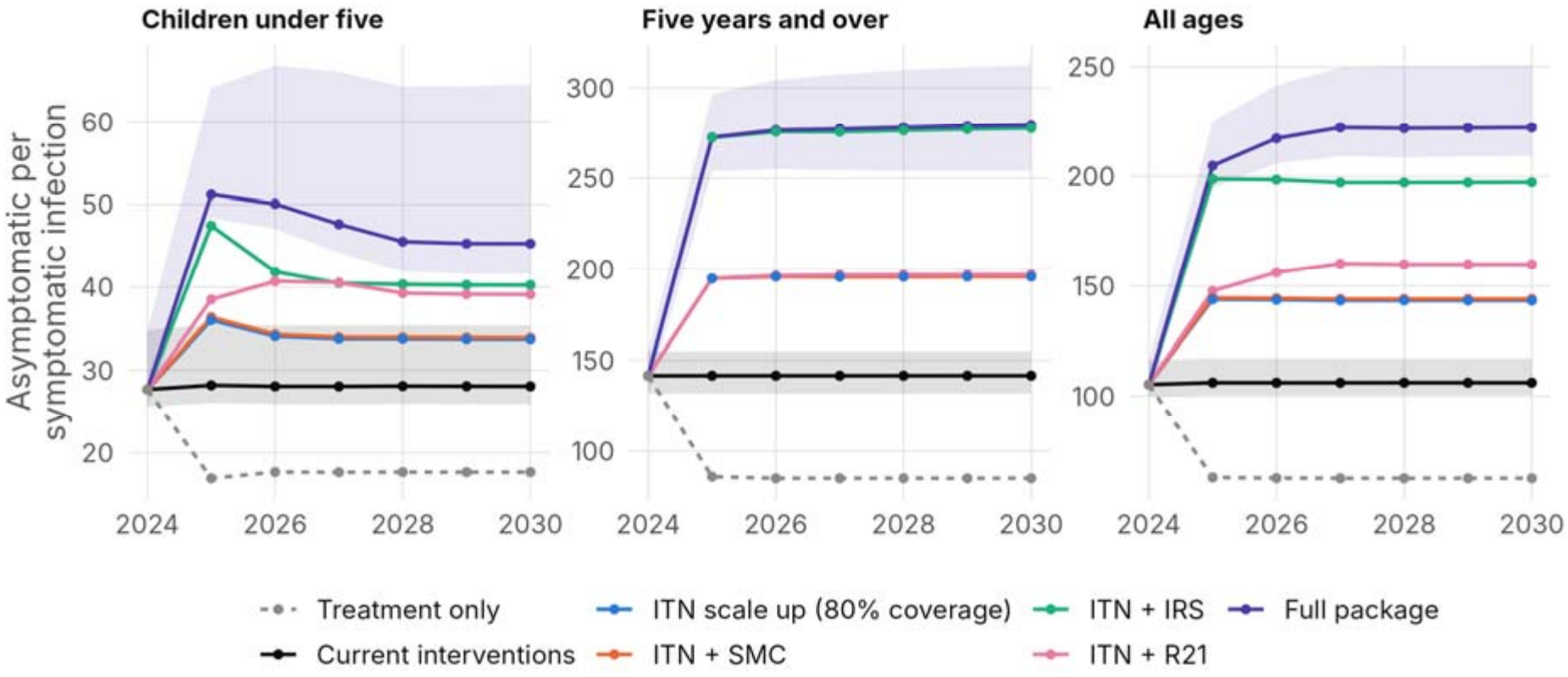
National asymptomatic-to-symptomatic prevalence ratio by age group, 2024–2030, under treatment only, current interventions and selected packages; bands indicate 95% UI for current interventions and the full package.

The age-specific ratios under the full package in 2030 were 45.3 (95% UI 41.6–64.5) in children younger than five years and 279.5 (95% UI 254.2–312.4) among people aged five years and older. Among children, the ratio was higher at the start of the projection (51.2 in 2025) and declined thereafter as infections present before intervention scale-up resolved. Among older individuals, the ratio remained elevated. In contrast, the treatment-only scenario reduced the all-age ratio to approximately 62 in 2030 (95% UI 59–69).

The denominator of this outcome included treated and untreated symptomatic infections. A sensitivity comparison excluding treated symptomatic individuals from the denominator produced larger numerical ratios—for example, 466.0 rather than 222.4 under the full package in 2030—but similar relative changes between scenarios (Supplementary Table S12). The reported increase in the prevalence ratio therefore reflects a shift in the relative sizes of infection compartments; it does not demonstrate an increase in the absolute prevalence of asymptomatic infection or establish that asymptomatic individuals became more infectious.

### 3.9 Uncertainty, sensitivity and robustness of findings

The 95% uncertainty intervals reported above were obtained from 200 parameter draws per the original uncertainty procedure, using covariance estimates adjusted for temporal correlation in monthly calibration residuals. The covariance inflation factors ranged from 3.5 to 14.9 across regions (Supplementary Table S4). These intervals quantify conditional uncertainty in the fitted parameters rather than all uncertainty associated with the model structure, reporting assumptions or intervention effectiveness.

Sensitivity analyses varied two fixed parameters that were not reliably identified from the calibration data: the rate of loss of temporary protection and the relative reinfection rate among recovered children. Following recalibration under the alternative assumptions, the national asymptomatic-to-symptomatic ratio under current interventions ranged from approximately 107 to 113, compared with 106 in the main analysis. The projected percentage reductions in clinical episodes changed by less than five percentage points (Supplementary Table S6).

Regional estimates were less stable. The asymptomatic-to-symptomatic ratio in individual regions changed by as much as 103% under the alternative assumptions, with particularly large changes in the Littoral and North. These changes coincided with shifts in the estimated probability of clinical infection among children. Regional rankings were also affected, with rank correlations against the main analysis as low as 0.88 (Supplementary Table S7).

The findings therefore provide stronger support for the broad contrast between clinical disease and the wider infection reservoir, and for the relative direction of the main intervention effects, than for precise comparisons of reservoir size between all regions. Particular caution is warranted in the North and Far North, where seasonal peak heights were not reproduced well; the South and Southwest, where survey prevalence targets differed substantially; and regions where the reporting fraction was estimated at an imposed boundary. No independent temporal holdout validation was reported in the original analysis.

## 4. Discussion

### 4.1 Principal findings and the asymptomatic reservoir

A key finding of this study is that the asymptomatic and submicroscopic reservoir is an intrinsic feature of *Plasmodium falciparum* transmission in Cameroon rather than a consequence of incomplete surveillance. The model estimated approximately 106 asymptomatic infections for every symptomatic infection, with most of this reservoir concentrated among older children and adults, who can remain infectious to mosquitoes for extended periods (Bousema et al. 2014; Okell et al. 2012; Whittaker et al. 2021; Lindblade et al. 2013). The ratio was about five times larger in people aged five and over than in children under five, because most infections of older people cause no symptoms and last for months, whereas a larger share of the infections of young children are clinical and end within days through treatment or recovery. By estimating separate age specific probabilities of clinical disease, our model identified the expected concentration of clinical malaria among young children while highlighting the predominance of asymptomatic infection in older age groups (Doolan et al. 2009; Griffin et al. 2014).

### 4.2 Changes in the asymptomatic-to-symptomatic ratio

The ratio of asymptomatic to symptomatic infections increased under all intervention scenarios that reduced clinical malaria, with the largest increases observed under the most effective intervention packages (Figure 7). This pattern arises because interventions rapidly reduce clinical episodes by preventing new infections, whereas existing asymptomatic infections decline more gradually. Interventions targeting primarily young children, such as SMC and RTS,S vaccination, increased the ratio within this age group but had limited impact on the underlying reservoir among older individuals. Consequently, reductions in reported malaria cases do not necessarily reflect proportional reductions in infection prevalence. As transmission declines, an increasing proportion of infections remains undetected by routine surveillance systems (Nguefack-Tsague et al. 2020), potentially leading to overestimation of progress when monitoring relies solely on reported cases. In settings where the asymptomatic reservoir remains substantial, interventions that directly target asymptomatic infections, such as mass drug administration or community wide testing and treatment, may be required to further reduce transmission (Gosling et al. 2011; World Health Organization 2015).

### 4.3 Surveillance reporting and interpretation

Routine surveillance data must be interpreted in the context of changes in testing and reporting practices over time. After incorporating temporal variation in diagnostic testing and facility reporting into the reporting index, most of the increase in reported malaria cases between 2015 and 2021 could be explained without requiring an underlying rise in transmission. Regional prevalence estimates from household surveys were critical for constraining infection levels, which cannot be inferred from case notifications alone. Similarly, incorporating the effects of ITNs and SMC during the calibration period ensured that intervention impacts already achieved were represented in the baseline transmission dynamics, thereby avoiding counting them twice when evaluating future intervention scenarios.

### 4.4 Comparative intervention effectiveness

Our findings confirm that vector control remains the most effective single strategy for reducing malaria burden, but its impact depends as much on how many people sleep under nets as on the type of net. With net use close to its current level, replacing standard nets with newer products, nets with piperonyl butoxide or dual active ingredient nets, was projected to avert 9% to 18% of clinical episodes over 2025 to 2030, because these nets work better against mosquitoes resistant to pyrethroids (Mosha et al. 2022; Tchouakui et al. 2023; World Health Organization 2023). Raising net use to 68% and 86% with the same dual active ingredient nets was projected to avert far more, 37% and 60% of clinical episodes, which shows how much can be gained by closing the gap between owning a net and using it (Njumkeng et al. 2019; Tamgno Eric et al. 2024). The projected effectiveness of IRS remains more uncertain because it depends on assumptions regarding mosquito mortality and the evolving impact of insecticide resistance (World Health Organization Regional Office for Africa 2007). Among interventions focused on children, SMC at high coverage produced the largest reductions in clinical episodes, while R21 vaccination was projected to avert more than twice as many episodes as RTS,S, consistent with the differences in their trial efficacy (Datoo et al. 2024; RTS,S Clinical Trials Partnership 2015). These findings reinforce the importance of integrated, regionally tailored intervention packages rather than reliance on any single control measure.

### 4.5 Strengths of the modelling approach

This study has several strengths. Models that do not account for age specific differences obscure the heterogeneity of malaria by averaging populations with markedly different infection and disease profiles; by fitting separate clinical probabilities to the cases reported for each age group, our model shows in which part of the population the reservoir lies. Each of the ten regions was calibrated separately to ten years of monthly routine data and to two national surveys, the reporting index was built from data on testing and facility reporting rather than fitted, and the interventions already in place were included in the calibration, so that their effect is not counted again in the scenarios. The uncertainty intervals allow for the correlation of monthly residuals, and the two fixed parameters that the data cannot inform, the duration of protection and the reinfection rate of recovered children, were varied in sensitivity analyses with their own calibrations.

### 4.6 Assumptions, uncertainty and limitations

Several limitations should be considered when interpreting these results. Age related differences were represented through variation in the probability that an infection becomes clinical rather than through an explicit model of acquired immunity. Consequently, the duration of infection in older individuals may be overestimated, and the ratio in this age group should be interpreted as an upper estimate. The model also does not capture potential long term declines in population immunity that may occur under sustained reductions in transmission. The five and over group combines school age children, who often carry the highest prevalence of infection (Walldorf et al. 2015; Gonçalves et al. 2017), with adults; the routine data do not separate these groups, so their contributions to the reservoir could not be estimated separately (Section 2.2). In nine regions, the share of episodes recorded was set by the 2018 survey rather than by the routine case counts, and identical reporting assumptions were applied across age groups. Historical ITN use was derived from national survey estimates, SMC coverage before 2023 was assumed constant at its 2023 level, and the observed decline in reported cases during 2023 and 2024, potentially associated with the 2022 to 2023 ITN distribution campaign (U.S. President’s Malaria Initiative 2023), was not reproduced. The rate of loss of protection could not be estimated (Table S5); across the sensitivity analyses on *γ* and *π*_1_ the national ratio under current interventions in 2030 ranged from 107 to 113, against 106 in the main analysis, and the reductions in clinical episodes changed by less than five percentage points (Table S6), but the ratio of the Littoral and the North changed markedly with the estimated clinical probability of children (Table S7). Finally, severe malaria was not modelled separately, uncertainty intervals reflect parameter uncertainty only, and regional populations were treated as closed systems within a deterministic framework. The results should therefore be interpreted as describing the relative effectiveness of interventions and the likely evolution of the hidden infection reservoir, rather than as precise forecasts of future malaria burden.

### 4.7 Implications for malaria control and future research

These findings have implications for malaria control research, policy and practice. For policy, falling numbers of reported cases should not be taken on their own as evidence of falling transmission: trends in routine data should be read together with testing rates, reporting completeness and survey prevalence, and surveys that measure infection in all age groups, with molecular methods able to detect submicroscopic infection (Okell et al. 2012), would show how much of the reservoir remains as clinical cases fall. For practice, the largest gains came from raising net use rather than from changing the type of net, so net distribution campaigns need sustained efforts to turn ownership into use, with the choice of product guided by local insecticide resistance; SMC and vaccines reduce clinical malaria in young children but leave the reservoir in older people largely unchanged, and so complement rather than replace vector control. Where the reservoir is large relative to reported cases, strategies that reach asymptomatic infections directly, such as mass drug administration or community wide testing and treatment, deserve evaluation (Gosling et al. 2011; World Health Organization 2015). For research, recording routine cases for school age children and adults separately, and measuring prevalence by age, would allow models with finer age groups and acquired immunity to be fitted, and would show how much school age children contribute to transmission in Cameroon.

## 5. Conclusion

In every region of Cameroon, people with asymptomatic or submicroscopic infection far outnumber people with symptoms, with about 106 for every symptomatic infection under current interventions, most of them aged five years and over, and this hidden reservoir grows relative to clinical disease as control improves. Falling numbers of reported cases are therefore not, on their own, evidence of falling transmission. Raising net use gave larger gains than new net products alone, and SMC and vaccines added benefit among children; age stratified transmission models fitted to routine surveillance and survey data can make the hidden reservoir visible and should complement case based monitoring as Cameroon moves towards malaria control and elimination.

Together, these findings suggest that effective malaria control requires not only reducing clinical disease but also understanding and addressing the hidden reservoir of infection. Integrating mechanistic transmission models with routine surveillance and prevalence data can provide a more complete picture of transmission dynamics and support the design of targeted intervention strategies as Cameroon progresses toward malaria control and eventual elimination.

## Data Availability

All data produced in the present study are available upon reasonable request to the authors

## Acknowledgements

We thank the National Malaria Control Program of Cameroon for the routine surveillance data.

## Funding

This research was funded in whole or in part by the Science for Africa Foundation (Grant DEL-22-001), with support from the Wellcome Trust and the UK Foreign, Commonwealth & Development Office, and is part of the EDCTP2 programme supported by the European Union. Additional support was provided through the Consortium for Leadership for Epidemiological-Economic Analysis for Epidemic Response in Africa (CLEAR-Africa), under the EPSILON programme (Grant EPS-006-2025), supported through a partnership involving the Science for Africa Foundation, the University of Oxford, and the Mastercard Foundation; the Malaria Modelling and Analytics: Leaders in Africa (MMALA) programme, funded by the Gates Foundation (Grant INV-047048); and the Central Africa International Centre of Excellence for Malaria Research (ICEMR), funded by the National Institutes of Health (NIH) (Award number : U19AI181593).

## Consent to Participate

Not applicable.

## Consent for Publication

Not applicable.

## Notes

### Competing Interest Statement

The authors have declared no competing interest.

