## supplementary material for "Accounting for the Asymptomatic Reservoir: Subnational Malaria Transmission Dynamics and Intervention Effectiveness in Cameroon Using an Age Stratified Model"

### S1. Model equations

The human equations of the main manuscript are written below for each age group. Births ($\mu N_{h}$) appear only in the equation for $S_{1}$; every equation of the under five group loses $\delta X_{1}$ by ageing, and every equation of the five and over group gains the same quantity from the matching compartment of the under five group. The forces of infection $\lambda_{j}$ and $\lambda_{m}$ and the seasonal function $\Phi\left( t \right)$ are given in the main manuscript (Equations 2, 3 and 4). The relative reinfection rate of recovered people is $\pi_{1}=0.75$ for children under five and $\pi_{2}=0.5$ for people aged five and over, and $\theta_{2j}=2/3\left( 1-\theta_{1j} \right)$, $\theta_{3j}=1/3\left( 1-\theta_{1j} \right)$, so that $\theta_{1j}+\theta_{2j}+\theta_{3j}=1$.

**Children under five (**$j=1$**).**

$$\frac{dS_{1}}{dt}=\mu N_{h}+\gamma R_{1}-\left( \lambda_{1}+\mu+\delta\right)S_{1}$$

(S1)

$$\frac{dE_{1}}{dt}=\lambda_{1}S_{1}-\left( \kappa+\mu+\delta\right)E_{1}$$

(S2)

$$\frac{dI_{c1}}{dt}=\theta_{11}\kappa E_{1}+\psi_{21}\lambda_{1}I_{a1}+\nu_{4}I_{s1}+\pi_{1}\theta_{11}\lambda_{1}R_{1}-\left( \nu_{1}+\psi_{3}\lambda_{1}+\tau_{1}w+\mu+\delta\right)I_{c1}$$

(S3)

$$\frac{dT_{c1}}{dt}=\tau_{1}wI_{c1}-\left( re_{1}+\mu+\delta\right)T_{c1}$$

(S4)

$$\frac{dI_{s1}}{dt}=\psi_{3}\lambda_{1}I_{c1}-\left( \nu_{4}+\tau_{2}w+\mu+\delta\right)I_{s1}$$

(S5)

$$\frac{dT_{s1}}{dt}=\tau_{2}wI_{s1}-\left( re_{2}+\mu+\delta\right)T_{s1}$$

(S6)

$$\frac{dI_{a1}}{dt}=\theta_{21}\kappa E_{1}+\nu_{1}I_{c1}+\pi_{1}\theta_{21}\lambda_{1}R_{1}+\psi_{1}\lambda_{1}I_{up1}-\left( \psi_{21}\lambda_{1}+\nu_{2}+\mu+\delta\right)I_{a1}$$

(S7)

$$\frac{dI_{up1}}{dt}=\theta_{31}\kappa E_{1}+\nu_{2}I_{a1}+\pi_{1}\theta_{31}\lambda_{1}R_{1}-\left( \psi_{1}\lambda_{1}+\nu_{3}+\mu+\delta\right)I_{up1}$$

(S8)

$$\frac{dR_{1}}{dt}=\nu_{3}I_{up1}+re_{1}T_{c1}+re_{2}T_{s1}-\left( \pi_{1}\lambda_{1}+\gamma+\mu+\delta\right)R_{1}$$

(S9)

**People aged five and over (**$j=2$**).**

$$\frac{dS_{2}}{dt}=\delta S_{1}+\gamma R_{2}-\left( \lambda_{2}+\mu\right)S_{2}$$

(S10)

$$\frac{dE_{2}}{dt}=\delta E_{1}+\lambda_{2}S_{2}-\left( \kappa+\mu\right)E_{2}$$

(S11)

$$\frac{dI_{c2}}{dt}=\delta I_{c1}+\theta_{12}\kappa E_{2}+\psi_{22}\lambda_{2}I_{a2}+\nu_{4}I_{s2}+\pi_{2}\theta_{12}\lambda_{2}R_{2}-\left( \nu_{1}+\psi_{3}\lambda_{2}+\tau_{1}w+\mu\right)I_{c2}$$

(S12)

$$\frac{dT_{c2}}{dt}=\delta T_{c1}+\tau_{1}wI_{c2}-\left( re_{1}+\mu\right)T_{c2}$$

(S13)

$$\frac{dI_{s2}}{dt}=\delta I_{s1}+\psi_{3}\lambda_{2}I_{c2}-\left( \nu_{4}+\tau_{2}w+\mu\right)I_{s2}$$

(S14)

$$\frac{dT_{s2}}{dt}=\delta T_{s1}+\tau_{2}wI_{s2}-\left( re_{2}+\mu\right)T_{s2}$$

(S15)

$$\frac{dI_{a2}}{dt}=\delta I_{a1}+\theta_{22}\kappa E_{2}+\nu_{1}I_{c2}+\pi_{2}\theta_{22}\lambda_{2}R_{2}+\psi_{1}\lambda_{2}I_{up2}-\left( \psi_{22}\lambda_{2}+\nu_{2}+\mu\right)I_{a2}$$

(S16)

$$\frac{dI_{up2}}{dt}=\delta I_{up1}+\theta_{32}\kappa E_{2}+\nu_{2}I_{a2}+\pi_{2}\theta_{32}\lambda_{2}R_{2}-\left( \psi_{1}\lambda_{2}+\nu_{3}+\mu\right)I_{up2}$$

(S17)

$$\frac{dR_{2}}{dt}=\delta R_{1}+\nu_{3}I_{up2}+re_{1}T_{c2}+re_{2}T_{s2}-\left( \pi_{2}\lambda_{2}+\gamma+\mu\right)R_{2}$$

(S18)

**Mosquitoes.** With $\mu_{m}'=\mu_{m}+\delta_{\mathrm{IRS}}\left( t \right)$,

$$\frac{dS_{m}}{dt}=\Lambda_{m}-\left( \lambda_{m}+\mu_{m}' \right)S_{m}$$

(S19)

$$\frac{dE_{m}}{dt}=\lambda_{m}S_{m}-\left( \sigma_{m}+\mu_{m}' \right)E_{m}$$

(S20)

$$\frac{dI_{m}}{dt}=\sigma_{m}E_{m}-\mu_{m}'I_{m}$$

(S21)

with $\Lambda_{m}=\mu_{m}'N_{m}$.

**Constant populations.** Let $N_{j}=S_{j}+E_{j}+I_{cj}+T_{cj}+I_{sj}+T_{sj}+I_{aj}+I_{upj}+R_{j}$ and $N_{h}=N_{1}+N_{2}$. Every flow between two compartments of the same age group appears in Equations S1 to S18 once as a loss and once as a gain; for example $\theta_{11}\kappa E_{1}$ leaves $E_{1}$ and enters $I_{c1}$, the three outcomes of an infection together leave $E_{j}$ at rate $\left( \theta_{1j}+\theta_{2j}+\theta_{3j} \right)\kappa=\kappa$, and reinfection takes recovered people out of $R_{j}$ at rate $\pi_{j}\lambda_{j}\left( \theta_{1j}+\theta_{2j}+\theta_{3j} \right)=\pi_{j}\lambda_{j}$. Adding the nine equations of each age group therefore leaves only births, deaths and ageing:

$$\frac{dN_{1}}{dt}=\mu N_{h}-\mu N_{1}-\delta N_{1}$$

(S22)

$$\frac{dN_{2}}{dt}=\delta N_{1}-\mu N_{2}$$

(S23)

$$\frac{dN_{h}}{dt}=\mu N_{h}-\mu\left( N_{1}+N_{2} \right)=0$$

(S24)

In the same way, adding Equations S19 to S21 gives $dN_{m}/dt=\Lambda_{m}-\mu_{m}'N_{m}=0$. Both populations are therefore constant; we set $N_{h}=N_{m}=1$, so that every state is a share, and the under five group settles at the share $N_{1}/N_{h}=\mu/\left( \mu+\delta\right)=15.3\%$. In the numerical solution the largest deviation of $N_{h}$ or $N_{m}$ from 1 over the calibration period was less than ${10}^{-13}$ in every region, which is rounding error.

**Numerical solution.** The 21 equations per region were solved with the LSODA method (Petzold 1983) of the R package deSolve (Soetaert et al. 2010) (relative tolerance ${10}^{-7}$, absolute tolerance ${10}^{-10}$), with the right hand side written in C; an R version gives the same solution. LSODA switches automatically between a method for nonstiff problems and one for stiff problems, which suits a system whose rates range from days (treatment) to years (ageing). The seasonal function $\Phi\left( t \right)$ is kept above 0.02 so that biting never stops completely. Solving the calibrated model with two methods for stiff problems, Radau IIA and backward differentiation formulas, changed the monthly model cases by a relative amount of at most $2\times{10}^{-5}$ in every region; the explicit Dormand and Prince method gave differences of at most $5\times{10}^{-3}$ in every region. The parameters were estimated with the Levenberg and Marquardt method for nonlinear least squares (Moré 1978; Elzhov et al. 2023); deSolve solves the equations at each step and is not itself the optimiser.

### S2. Model assumptions

**A1.** Each region is a closed population: people and mosquitoes do not move between regions, and the ten regions are modelled and calibrated separately.

**A2.** The population size of each region is constant in the model: births ($\mu N_{h}$) equal deaths (Equation S24). All births enter the susceptible compartment of the under five group ($S_{1}$); no one is born into the five and over group.

**A3.** The population has two age groups, children under five and people aged five and over, the groups in which routine cases are recorded (main manuscript, Section 2.2). At any time, a share $\delta$ per unit of time of the people in each compartment of the under five group moves to the same compartment of the five and over group, so children keep the infection state they are in when they turn five. The five and over group receives people only through this ageing.

**A4.** Within a region, people of the same age group mix homogeneously and are bitten at the same rate; children under five are bitten less than older people ($\rho_{1}<\rho_{2}$).

**A5.** The difference between children and older people in how often an infection causes symptoms is represented by age specific probabilities $\theta_{1j}$, $\theta_{2j}$, $\theta_{3j}$, estimated from the cases reported for each age group. The model does not represent the gradual acquisition of immunity with repeated infection.

**A6.** Recovered people are temporarily protected, by the prophylaxis left by treatment and by partial protection after an infection clears. They are infected again at a reduced rate $\pi_{j}\lambda_{j}$, which is higher in children under five ($\pi_{1}=0.75$) than in people aged five and over ($\pi_{2}=0.5$) because young children have less acquired immunity, and the outcome of the new infection depends only on their age group. Both age groups lose protection at the same rate $\gamma$.

**A7.** A new infectious bite in a person who is already infected can make an asymptomatic infection clinical ($\psi_{2j}$, equal to $\theta_{1j}$), a submicroscopic infection patent ($\psi_{1}$), or an uncomplicated case severe ($\psi_{3}$).

**A8.** The durations of the infection states, the treatment rates and the treatment efficacies are the same in both age groups.

**A9.** Untreated clinical, severe, asymptomatic and submicroscopic infections are infectious to mosquitoes; treated people are not.

**A10.** The mosquito population size is constant; seasonality changes biting through $\Phi\left( t \right)$ in the same way for all people of a region.

**A11.** Interventions act through the force of infection (nets, SMC, vaccines), mosquito mortality (indoor residual spraying) and the treatment rates (case management). SMC and vaccines protect children under five only and are represented as a reduction in their risk of infection equal to efficacy times coverage times the eligible share.

**A12.** The interventions of 2011 to 2024 are included at their observed levels during the calibration (Table S2); future scenarios change them from 2025 onwards, starting from the state reached at the end of 2024.

**A13.** Intermittent preventive treatment in pregnancy is not represented, because pregnant women are not a separate group in the model.

**A14.** The model is deterministic: chance events are not modelled.

### S3. Parameters

Table S1: Model parameters. Rates are per day unless stated. Estimated parameters are fitted for each region (Table S4).

| Parameter | Description | Value | Reference |
| --- | --- | --- | --- |
|  | **Transmission and natural history** |  |  |
| $\beta_{h}$ | Transmission parameter, human to mosquito | Estimated |  |
| $\beta_{m}$ | Transmission probability, mosquito to human | 0.59 | (Winskill et al. 2017) |
| $a$ | Mosquito biting rate on people | 0.307 | One blood meal every 3 days, 92% on people (Charles et al. 2025) |
| $\mu$ | Human birth and death rate | 0.036 per year | Gives the under five share of 15.3% (United Nations, Department of Economic and Social Affairs, Population Division 2024) |
| $\mu_{m}$ | Mosquito mortality rate | 0.132 | *Anopheles gambiae* (Charles et al. 2025) |
| $\kappa$ | Rate of leaving the exposed compartment $E_{j}$ | 1/12 | (Griffin et al. 2010) |
| $\sigma_{m}$ | Rate of leaving the exposed mosquito compartment $E_{m}$ | 1/10 | (Winskill et al. 2017) |
| $\theta_{1j}$ | Probability from $E_{j}$ to $I_{cj}$, age group $j$ | Estimated for each age group | Starting value 0.792 (Griffin et al. 2014) |
| $\theta_{2j}$, $\theta_{3j}$ | Probability from $E_{j}$ to $I_{aj}$ and to $I_{upj}$ | $2/3\left( 1-\theta_{1j} \right)$, $1/3\left( 1-\theta_{1j} \right)$ | Ratio 2 to 1 (0.10 to 0.05) (World Health Organization 2020) |
| $\gamma$ | Rate of loss of protection, $R_{j}$ to $S_{j}$, both age groups | 0.03 (0.01 and 0.05 in sensitivity analyses) | Middle of the range 0.01 to 0.05 (Griffin et al. 2014) |
| $\alpha_{1}$, $\phi_{1}$ | Amplitude and timing of the yearly seasonal term | Estimated | Starting values from rainfall (Table S3) |
| $\alpha_{2}$, $\phi_{2}$ | Amplitude and timing of the six monthly seasonal term | Estimated | Starting values from rainfall (Table S3) |
| $\nu_{1}$ | Rate from $I_{cj}$ to $I_{aj}$ | 1/5 | (Winskill et al. 2017) |
| $\nu_{2}$ | Rate from $I_{aj}$ to $I_{upj}$ | 1/195 | (Winskill et al. 2017) |
| $\nu_{3}$ | Rate from $I_{upj}$ to $R_{j}$ | 1/110 | (Winskill et al. 2017) |
| $\nu_{4}$ | Rate from $I_{sj}$ to $I_{cj}$ | 1/5 | Assumed equal to $\nu_{1}$ |
| $\psi_{1}$ | Probability from $I_{upj}$ to $I_{aj}$ on a new bite | 0.2 | Lower end of the range 0.2 to 0.5 (Griffin et al. 2014) |
| $\psi_{2j}$ | Probability from $I_{aj}$ to $I_{cj}$ on a new bite | $\theta_{1j}$ | Same as for a new infection in the same age group |
| $\psi_{3}$ | Probability from $I_{cj}$ to $I_{sj}$ on a new bite | 1 | Largest value; reported cases are fitted as the total of uncomplicated and severe cases (main manuscript, Section 2.2) |
| $\pi_{1}$, $\pi_{2}$ | Relative rate of reinfection of recovered people, $R_{j}$ to $I_{cj}$, $I_{aj}$, $I_{upj}$, under five and five and over | 0.75 (0.5 and 1 in sensitivity analyses), 0.5 | Five and over: largest reduction in the probability of infection from acquired immunity ($b_{1}=0.5$) (Griffin et al. 2014); under five: assumption, halfway between no reduction and that reduction |
| $\tau_{1}$, $\tau_{2}$ | Treatment rate, uncomplicated and severe malaria | 0.33 | $\tau_{1}w=\nu_{1}$: about half of clinical episodes treated (main manuscript, Section 2.2) (Institut National de la Statistique and ICF 2020) |
| $w$ | Probability of seeking treatment | 0.61 | Care sought for fever, 2018 survey (Institut National de la Statistique and ICF 2020) |
| $r$ | Recovery rate under treatment | 1/5 | (Winskill et al. 2017) |
| $e_{1}$, $e_{2}$ | Treatment efficacy, uncomplicated and severe malaria | 0.915, 0.80 | (World Health Organization 2020) |
| $\Lambda_{m}$ | Mosquito recruitment rate | $\left( \mu_{m}+\delta_{\mathrm{IRS}} \right)N_{m}$ | Constant mosquito population (Section S1) |
|  | **Age structure, interventions and reporting** |  |  |
| $\delta$ | Rate of moving from the under five to the five and over group | 1/5 per year | Width of the under five group (5 years) |
| $\rho_{1}$, $\rho_{2}$ | Relative biting rate, under five and five and over | 0.444, 1.100 | Age and biting relation (Griffin et al. 2010; Winskill et al. 2017) |
| $U\left( t \right)$ | Share of people sleeping under an ITN | Table S2 | (U.S. President’s Malaria Initiative 2023) |
| $\varepsilon_{N}$ | Reduction in bites given by a net | 0.45 standard; 0.52 PBO; 0.55 MAGNet; 0.58 Interceptor G2 | (Pryce et al. 2018; Mosha et al. 2022; World Health Organization 2023) |
| $\varepsilon_{S}$, $c_{S}\left( t \right)$, $e_{S}$ | SMC efficacy, coverage and eligible share of under fives | 0.74, 0.961, 57/60 | (Meremikwu et al. 2012; SMC Alliance 2024) |
| $\varepsilon_{V}$, $c_{V}\left( t \right)$, $e_{V}$ | Vaccine efficacy, coverage with three doses and eligible share of under fives | 0.36 (RTS,S), 0.75 (R21); scenario; 54/60 | (RTS,S Clinical Trials Partnership 2015; Datoo et al. 2024) |
| $\delta_{\mathrm{IRS}}\left( t \right)$ | Increase in mosquito mortality from indoor residual spraying | $1/15\times$ share of houses sprayed | (World Health Organization Regional Office for Africa 2007) |
| $R\left( t \right)$ | Reporting index | Data, 1 in 2018 (main manuscript, Equation 1) | (U.S. President’s Malaria Initiative 2023; Cibulskis et al. 2011) |
| $q$ | Share of clinical episodes recorded in 2018 | Estimated, between 0.21 and $0.61/maxR\left( t \right)$ | Limits from the 2018 survey (Institut National de la Statistique and ICF 2020) |

### S4. Data and interventions of the calibration period

Table S2: Interventions included in the force of infection during the calibration period (2011 to 2024).

| Intervention | Values used | Source |
| --- | --- | --- |
| ITN use, $U\left( t \right)$ | Share of children under five who slept under an ITN: 21% (2011), 55% (2014), 60% (2018), 58% (2022), interpolated between surveys and held at the 2022 value; national values in every region; standard pyrethroid nets, $\varepsilon_{N}=0.45$ | National surveys (U.S. President’s Malaria Initiative 2023); (Pryce et al. 2018) |
| SMC, $s_{1}\left( t \right)$ | North and Far North from 2016, four monthly cycles (July to October), coverage 96.1% (2023 value, used for all years), efficacy 0.74, eligible share 57/60 | (SMC Alliance 2024; Meremikwu et al. 2012) |
| Vaccination, $v_{1}\left( t \right)$ | RTS,S introduced in January 2024 in 42 of 206 districts, third dose coverage 46%; included from 2025 | (World Health Organization Regional Office for Africa 2024; Gavi, the Vaccine Alliance 2025) |
| Indoor residual spraying | Not used at scale; $\delta_{\mathrm{IRS}}=0$ | (U.S. President’s Malaria Initiative 2023) |
| Case management | Treatment rates $\tau_{1}w$, $\tau_{2}w$ throughout | (Institut National de la Statistique and ICF 2020) |

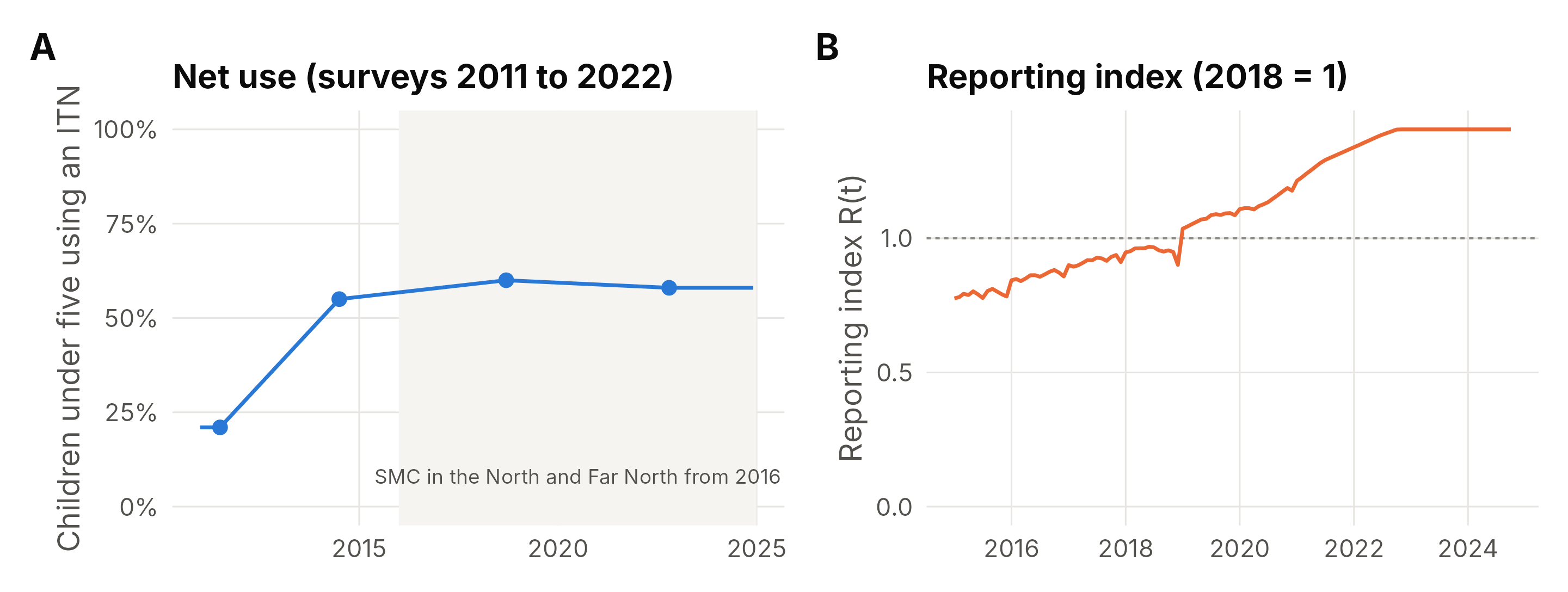

S1: (A) Net use in the national surveys (U.S. President’s Malaria Initiative 2023) as included in the force of infection, and the period of SMC in the North and Far North. (B) National reporting index $R\left( t \right)$, built from facility reporting completeness, testing of febrile children and the districts present in the extract (Equation 1 of the main manuscript); it equals 1 in 2018.

The RDT prevalence targets were taken from the 2018 Demographic and Health Survey (fieldwork 16 June 2018 to 19 January 2019) and the 2022 Malaria Indicator Survey (fieldwork 22 August to 1 December 2022) (Institut National de la Statistique and ICF 2020; Institut National de la Statistique 2020, 2023). Both surveys report Yaoundé and Douala separately from the rest of the Centre and Littoral; the two parts of each region were combined with the population shares of the two cities in the 2005 census (58.7% of the Centre and 76.0% of the Littoral) (Bureau Central des Recensements et des Études de Population 2010). Regional population shares come from the 2015 projections of the National Institute of Statistics (Bureau Central des Recensements et des Études de Population 2010; Brinkhoff 2026), applied to the national totals of the World Population Prospects 2024 (United Nations, Department of Economic and Social Affairs, Population Division 2024). Rainfall is the dekadal CHIRPS rainfall by region (three periods of about ten days in each month) (Funk et al. 2015; World Food Programme 2026), summed by month.

Data harmonisation and interpretation. The population-weighted combination of Yaoundé with the rest of Centre and Douala with the rest of Littoral provides region-level prevalence targets that correspond to the ten-region calibration framework. The underlying survey fieldwork windows differ from the calendar-year labels; fitted prevalence should therefore be compared over the relevant survey periods rather than at an arbitrarily selected single date. Regional rainfall aggregation and the use of national historical net-use estimates are additional sources of approximation.

### S5. Calibration

#### S5.1 Seasonal function fitted to rainfall

The seasonal function of the model (Equation 2 of the main manuscript) was fitted by nonlinear least squares (minpack.lm (Elzhov et al. 2023)) to the monthly rainfall of each region for 2005 to 2024, divided by its long term mean (240 values per region), starting from the linear harmonic regression on $\cos2\pi t$, $\sin2\pi t$, $\cos4\pi t$ and $\sin4\pi t$. The fitted timings, moved 1.5 months later, and half the fitted amplitudes were the starting values of the transmission seasonality, which was then estimated with the other parameters.

Rainfall-to-transmission interpretation. The rainfall fit provides starting values for the phase and amplitude of seasonal transmission forcing, not a direct estimate of mosquito abundance or a causal rainfall effect. The phase shift and amplitude scaling described above were imposed before joint calibration to the surveillance and prevalence targets; the resulting fitted transmission seasonality may therefore differ from the rainfall climatology, as illustrated in Figure S2.

Table S3: Seasonal function fitted to rainfall, 2005 to 2024 (standard errors in brackets; $R^{2}$ against the monthly climatology; peak month of the fitted function), and the calibrated seasonal forcing of transmission. $\phi_{1}$ is a fraction of a year from 1 January and $\phi_{2}$ lies within the first half year, the period of the second term.

| Region | Rainfall: $\alpha_{1}$ | Rainfall: $\phi_{1}$ | Rainfall: $\alpha_{2}$ | Rainfall: $\phi_{2}$ | Rainfall: $R^{2}$ | Rainfall: Peak | Calibrated transmission: $\alpha_{1}$ | Calibrated transmission: $\alpha_{2}$ | Calibrated transmission: Peak |
| --- | --- | --- | --- | --- | --- | --- | --- | --- | --- |
| Adamawa | 1.09 (0.02) | 0.573 (0.004) | 0.24 (0.02) | 0.206 (0.008) | 0.95 | Aug | 0.05 | 0.10 | May |
| Centre | 0.69 (0.03) | 0.595 (0.006) | 0.54 (0.03) | 0.275 (0.004) | 0.88 | Sep | 0.07 | 0.05 | Apr |
| East | 0.50 (0.02) | 0.605 (0.007) | 0.51 (0.02) | 0.282 (0.004) | 0.91 | Oct | 0.07 | 0.08 | May |
| Far North | 1.57 (0.04) | 0.581 (0.004) | 0.76 (0.04) | 0.092 (0.004) | 0.97 | Aug | 0.58 | 0.25 | Sep |
| Littoral | 0.87 (0.03) | 0.596 (0.005) | 0.35 (0.03) | 0.221 (0.006) | 0.98 | Sep | 0.02 | 0.02 | Apr |
| North | 1.33 (0.03) | 0.579 (0.003) | 0.34 (0.03) | 0.129 (0.007) | 0.96 | Aug | 0.39 | 0.18 | Sep |
| Northwest | 1.00 (0.02) | 0.573 (0.003) | 0.28 (0.02) | 0.191 (0.006) | 0.95 | Aug | 0.12 | 0.10 | May |
| South | 0.30 (0.03) | 0.616 (0.015) | 0.73 (0.03) | 0.295 (0.003) | 0.87 | Oct | 0.08 | 0.06 | May |
| Southwest | 0.93 (0.02) | 0.582 (0.004) | 0.28 (0.02) | 0.177 (0.006) | 0.98 | Aug | 0.06 | 0.02 | Apr |
| West | 0.94 (0.02) | 0.581 (0.004) | 0.33 (0.02) | 0.212 (0.005) | 0.96 | Aug | 0.11 | 0.06 | May |

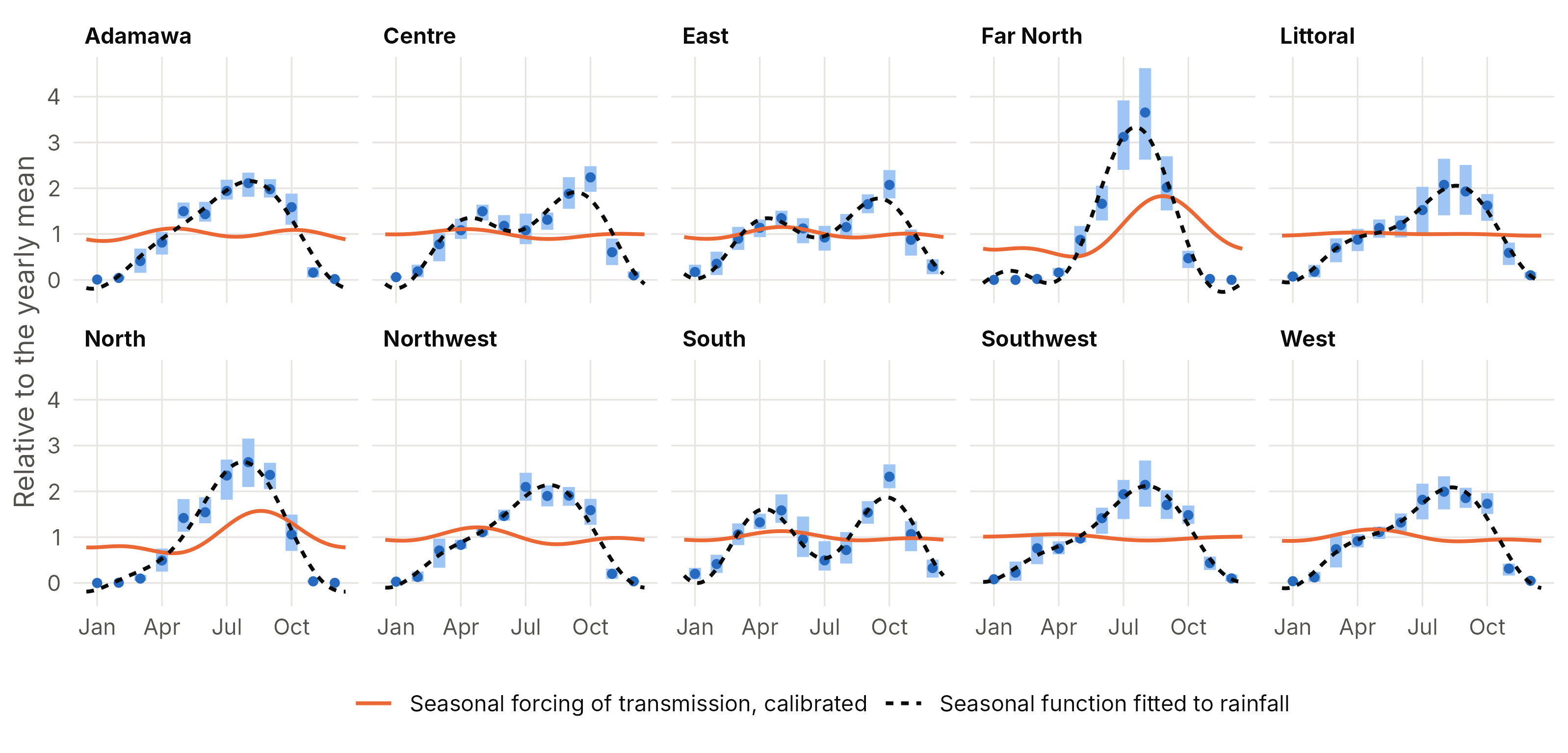

Figure S2: Monthly rainfall relative to its yearly mean (points: mean of 2005 to 2024; bars: 10th to 90th percentile of the years) (Funk et al. 2015; World Food Programme 2026), the seasonal function fitted to rainfall, and the calibrated seasonal forcing of transmission $\Phi\left( t \right)$.

#### S5.2 Calibrated parameters and uncertainty

The 95% confidence intervals of Table S4 come from the covariance matrix $s^{2}\left( J^{\top}J \right)^{-1}$, where $J$ is the Jacobian of the weighted residuals at the optimum and $s^{2}$ the residual variance, multiplied by $\left( 1+r \right)/\left( 1-r \right)$, where $r$ is the mean lag one autocorrelation of the monthly residuals of log cases of the two age groups (set to 0 when negative) (Bence 1995). Without this factor the intervals would treat the 236 monthly values as independent, which they are not. Parameters at the end of their range were held at that value; the 200 parameter sets of the projections were drawn from the normal distribution of the other parameters on the scale on which they were estimated.

These intervals and the projection uncertainty intervals are conditional on the selected model structure, fixed natural-history and intervention parameters, reporting-index construction, and the local covariance approximation. The autocorrelation adjustment reduces the overstatement of precision that would result from treating serial monthly residuals as independent, but it does not account for every form of model discrepancy. Parameters fixed at optimisation bounds are not sampled as freely varying parameters, so the resulting uncertainty may underrepresent uncertainty in poorly identified directions.

Table S4: Calibrated parameters by region, with 95% confidence intervals. $\phi_{1}$ is a fraction of a year from 1 January and $\phi_{2}$ lies within the first half year. ^b^The best fit was obtained at the end of the range of values considered for the parameter (Table S1): 0.21 or 0.43 for $q$, set by the 2018 survey, and 0.95 for $\theta_{11}$; the value is kept and no interval is given. ^c^Factor $\left( 1+r \right)/\left( 1-r \right)$ applied to the covariance matrix for the lag one autocorrelation $r$ of the monthly residuals. RMSE: root mean square of the residuals of log monthly reported cases, both age groups. $\gamma=0.03$ per day in all regions.

| Parameter | Adamawa | Centre | East | Far North | Littoral |
| --- | --- | --- | --- | --- | --- |
| $\beta_{h}$ | 0.397 (0.151; 1.045) | 0.267 (0.188; 0.380) | 0.641 (0.143; 2.880) | 0.312 (0.124; 0.783) | 0.097 (0.073; 0.128) |
| $\alpha_{1}$ | 0.05 (0.00; 0.14) | 0.07 (0.03; 0.12) | 0.07 (0.00; 0.19) | 0.58 (0.46; 0.69) | 0.02 (0.00; 0.08) |
| $\phi_{1}$ | 0.52 (0.21; 0.82) | 0.22 (0.13; 0.31) | 0.40 (0.19; 0.62) | 0.71 (0.68; 0.74) | 0.38 (0.00; 0.76) |
| $\alpha_{2}$ | 0.10 (0.00; 0.21) | 0.05 (0.00; 0.10) | 0.08 (0.00; 0.20) | 0.25 (0.15; 0.36) | 0.02 (0.00; 0.08) |
| $\phi_{2}$ | 0.32 (0.24; 0.40) | 0.34 (0.27; 0.42) | 0.37 (0.26; 0.48) | 0.18 (0.15; 0.22) | 0.25 (−0.08; 0.58) |
| $\theta_{11}$ | 0.61 (0.24; 0.89) | 0.58 (0.41; 0.73) | 0.39 (0.16; 0.70) | 0.63 (0.22; 0.91) | 0.95^b^ |
| $\theta_{12}$ | 0.08 (0.03; 0.17) | 0.10 (0.07; 0.15) | 0.04 (0.02; 0.11) | 0.07 (0.03; 0.14) | 0.23 (0.19; 0.26) |
| $q$ | 0.21^b^ | 0.21^b^ | 0.43^b^ | 0.43^b^ | 0.25 (0.21; 0.40) |
| Sum of squares | 449 | 230 | 316 | 971 | 215 |
| RMSE, log cases | 0.28 | 0.20 | 0.23 | 0.40 | 0.19 |
| Variance inflation^c^ | 8.9 | 3.9 | 14.9 | 6.1 | 9.1 |

| Parameter | North | Northwest | South | Southwest | West |
| --- | --- | --- | --- | --- | --- |
| $\beta_{h}$ | 0.405 (0.186; 0.880) | 0.091 (0.084; 0.097) | 0.476 (0.311; 0.729) | 0.162 (0.140; 0.188) | 0.116 (0.083; 0.161) |
| $\alpha_{1}$ | 0.39 (0.30; 0.49) | 0.12 (0.04; 0.21) | 0.08 (0.04; 0.11) | 0.06 (0.00; 0.15) | 0.11 (0.04; 0.18) |
| $\phi_{1}$ | 0.69 (0.66; 0.72) | 0.31 (0.21; 0.42) | 0.37 (0.31; 0.44) | 0.20 (−0.08; 0.47) | 0.35 (0.26; 0.44) |
| $\alpha_{2}$ | 0.18 (0.10; 0.27) | 0.10 (0.00; 0.19) | 0.06 (0.02; 0.09) | 0.02 (0.00; 0.13) | 0.06 (0.00; 0.14) |
| $\phi_{2}$ | 0.16 (0.12; 0.20) | 0.37 (0.29; 0.45) | 0.37 (0.32; 0.43) | 0.35 (−0.06; 0.75) | 0.36 (0.26; 0.46) |
| $\theta_{11}$ | 0.72 (0.31; 0.94) | 0.95^b^ | 0.17 (0.13; 0.22) | 0.95^b^ | 0.45 (0.27; 0.64) |
| $\theta_{12}$ | 0.07 (0.04; 0.13) | 0.25 (0.20; 0.30) | 0.02 (0.02; 0.03) | 0.19 (0.15; 0.24) | 0.09 (0.06; 0.14) |
| $q$ | 0.21^b^ | 0.43^b^ | 0.43^b^ | 0.43^b^ | 0.43^b^ |
| Sum of squares | 600 | 480 | 146 | 447 | 279 |
| RMSE, log cases | 0.32 | 0.29 | 0.15 | 0.24 | 0.22 |
| Variance inflation^c^ | 5.1 | 8.5 | 3.5 | 12.0 | 9.2 |

Similar objective-function values across markedly different fitted protection durations indicate that this parameter is not practically identified by the available calibration targets. Fixing its value is therefore a modelling decision, not an empirical estimate of the true duration of protection. Table S6 evaluates selected alternatives, but those analyses do not establish that all plausible structural assumptions would yield the same projections.

Table S5: First calibration, with the rate of loss of protection $\gamma$ estimated ($1/\gamma$ between 20 days and 10 years). Very different values of $\gamma$ gave almost the same fit as $\gamma$ fixed at 0.03 per day, so the data do not determine it.

| Region | Estimated $1/\gamma$ (days) | Sum of squares, $\gamma$ estimated | Sum of squares, $\gamma=0.03$ |
| --- | --- | --- | --- |
| Adamawa | 53 | 448.9 | 448.9 |
| Centre | 20 | 229.6 | 229.6 |
| East | 3,650 | 315.6 | 315.8 |
| Far North | 20 | 966.8 | 971.2 |
| Littoral | 20 | 215.3 | 215.4 |
| North | 20 | 595.5 | 600.3 |
| Northwest | 20 | 479.6 | 480.1 |
| South | 20 | 146.2 | 146.2 |
| Southwest | 3,650 | 441.1 | 447.1 |
| West | 3,650 | 278.6 | 279.4 |

Table S6 gives the national results of four sensitivity analyses on the two fixed parameters that the data cannot inform: the rate of loss of protection $\gamma$ (0.01 and 0.05 per day instead of 0.03) and the relative reinfection rate of recovered children under five $\pi_{1}$ (0.5, the value of people aged five and over, and 1, no protection against reinfection, instead of 0.75). Each analysis has its own calibration, so the fit to the data is kept in each case. Across the four analyses the national ratio under current interventions in 2025 ranged from 107 to 113, against 106 in the main analysis, and the reductions in clinical episodes changed by less than five percentage points.

Table S6: Sensitivity of the national results to the rate of loss of protection $\gamma$ and to the relative reinfection rate of recovered children under five $\pi_{1}$. Each analysis has its own calibration; central estimates.

| Scenario | Reduction in clinical episodes, 2025 to 2030 (%) | Asymptomatic per symptomatic infection, 2030: Under five | Asymptomatic per symptomatic infection, 2030: Five and over | Asymptomatic per symptomatic infection, 2030: All ages |
| --- | --- | --- | --- | --- |
| ***Main analysis (***$\gamma=0.03$ ***per day,*** $\pi_{1}=0.75$***); total sum of squares 4,134*** |  |  |  |  |
| Current interventions | reference | 28.1 | 141.6 | 106.1 |
| Treatment only | −94.7 | 17.7 | 85.0 | 62.4 |
| ITN scale up (80% coverage) | 36.5 | 33.7 | 195.9 | 143.3 |
| R21 vaccine (60%) | 10.0 | 33.9 | 142.4 | 117.8 |
| Full package | 67.5 | 45.3 | 279.5 | 222.4 |
| $\gamma=0.01$ ***per day; total sum of squares 4,170*** |  |  |  |  |
| Current interventions | reference | 31.1 | 149.8 | 112.9 |
| Treatment only | −96.8 | 19.9 | 89.0 | 66.3 |
| ITN scale up (80% coverage) | 37.0 | 37.5 | 208.4 | 153.2 |
| R21 vaccine (60%) | 10.0 | 37.6 | 150.7 | 125.1 |
| Full package | 68.1 | 50.4 | 300.9 | 239.4 |
| $\gamma=0.05$ ***per day; total sum of squares 4,124*** |  |  |  |  |
| Current interventions | reference | 29.5 | 150.3 | 112.2 |
| Treatment only | −93.8 | 18.8 | 91.2 | 66.7 |
| ITN scale up (80% coverage) | 36.0 | 34.7 | 204.8 | 149.1 |
| R21 vaccine (60%) | 10.1 | 35.5 | 151.1 | 124.6 |
| Full package | 66.7 | 45.6 | 284.8 | 226.2 |
| $\pi_{1}=0.5$***; total sum of squares 4,132*** |  |  |  |  |
| Current interventions | reference | 27.9 | 142.6 | 106.7 |
| Treatment only | −92.7 | 17.6 | 85.7 | 63.1 |
| ITN scale up (80% coverage) | 36.1 | 33.5 | 197.3 | 143.9 |
| R21 vaccine (60%) | 9.9 | 33.9 | 143.4 | 118.4 |
| Full package | 66.9 | 45.5 | 281.5 | 223.0 |
| $\pi_{1}=1$***; total sum of squares 4,135*** |  |  |  |  |
| Current interventions | reference | 29.6 | 148.2 | 110.8 |
| Treatment only | −95.7 | 18.9 | 89.7 | 65.5 |
| ITN scale up (80% coverage) | 36.4 | 34.8 | 202.0 | 147.4 |
| R21 vaccine (60%) | 10.2 | 35.5 | 149.0 | 123.1 |
| Full package | 67.2 | 45.4 | 280.9 | 224.0 |

Table S7 gives the ratio for each region. In most regions the analyses changed it by less than 5%, but in the Littoral and the North the estimated clinical probability of children, and with it the ratio, changed markedly between the analyses.

Regional sensitivity. The larger shifts in Littoral and North should be read alongside the fitted clinical-probability parameters in Table S7. Their sensitivity indicates that some regional asymptomatic-to-symptomatic ratios depend on parameter trade-offs even when overall calibration fit remains similar.

Table S7: Ratio of asymptomatic to symptomatic infection, all ages, under current interventions in 2025, by region in the main analysis and in each sensitivity analysis, with the estimated clinical probability of children $\theta_{11}$ in brackets; central estimates.

| Region | Main analysis | $\gamma=0.01$ | $\gamma=0.05$ | $\pi_{1}=0.5$ | $\pi_{1}=1$ |
| --- | --- | --- | --- | --- | --- |
| Adamawa | 90 (0.61) | 88 (0.60) | 91 (0.61) | 91 (0.60) | 89 (0.62) |
| Centre | 97 (0.58) | 94 (0.57) | 98 (0.58) | 98 (0.57) | 96 (0.59) |
| East | 122 (0.39) | 121 (0.39) | 123 (0.40) | 123 (0.38) | 121 (0.41) |
| Far North | 121 (0.63) | 118 (0.63) | 122 (0.63) | 121 (0.63) | 121 (0.63) |
| Littoral | 93 (0.95) | 99 (0.88) | 160 (0.62) | 93 (0.95) | 158 (0.62) |
| North | 97 (0.72) | 197 (0.42) | 98 (0.72) | 98 (0.72) | 98 (0.72) |
| Northwest | 89 (0.95) | 85 (0.95) | 90 (0.95) | 89 (0.95) | 88 (0.95) |
| South | 303 (0.17) | 299 (0.17) | 305 (0.17) | 305 (0.16) | 301 (0.17) |
| Southwest | 74 (0.95) | 71 (0.95) | 75 (0.95) | 75 (0.95) | 74 (0.95) |
| West | 205 (0.45) | 198 (0.44) | 207 (0.45) | 207 (0.45) | 205 (0.45) |

#### S5.3 Fit to the data

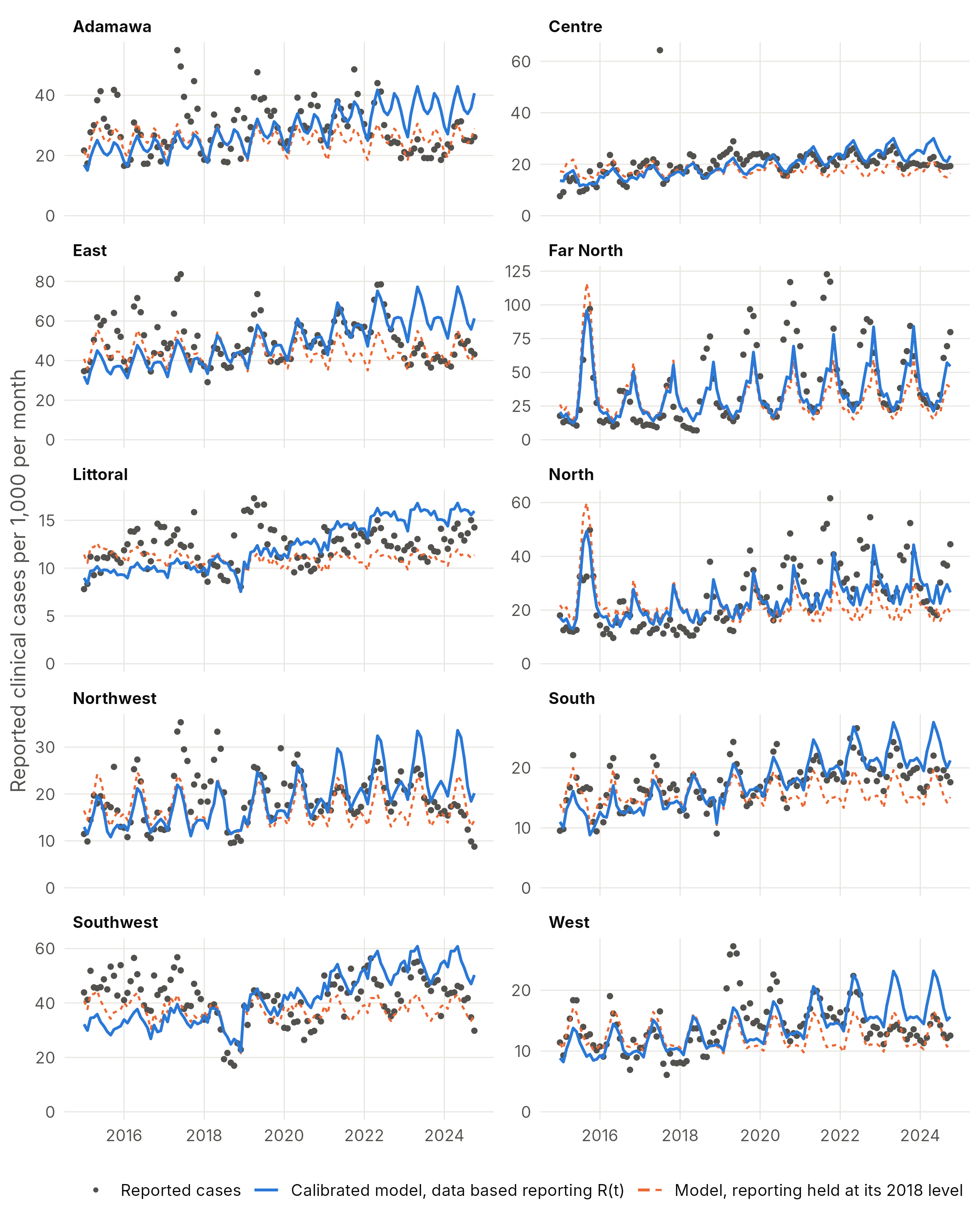

Figure S3: Children under five: reported clinical cases (uncomplicated plus severe) per 1,000 children per month, the calibrated model with the data based reporting index $R\left( t \right)$, and the same model with reporting held at its 2018 level (only the share of districts present varies), January 2015 to October 2024. The difference between the two model lines is the part of the change in reported cases explained by testing and reporting.

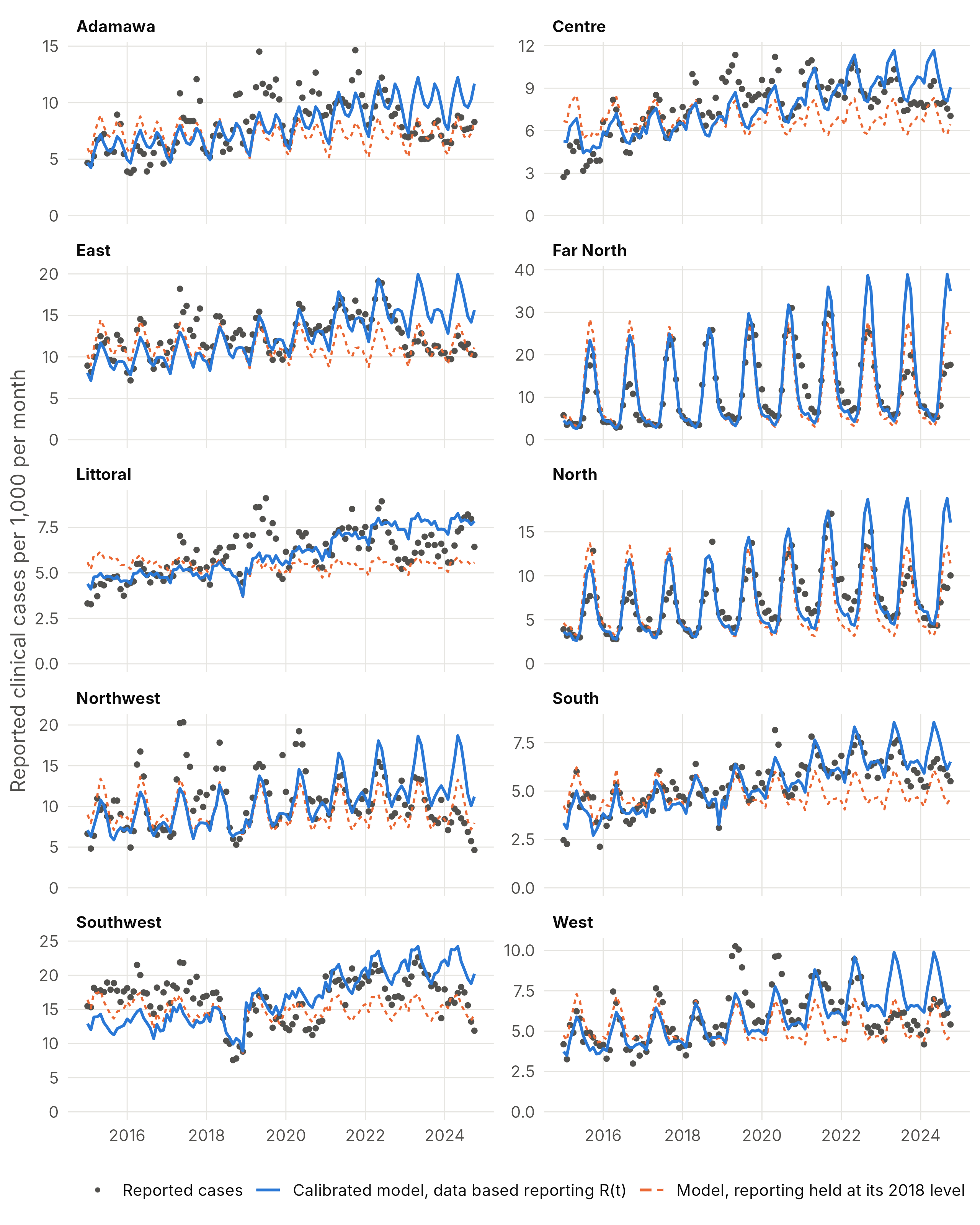

Figure S4: People aged five and over: reported clinical cases per 1,000 per month, calibrated model and model with reporting held at its 2018 level, January 2015 to October 2024.

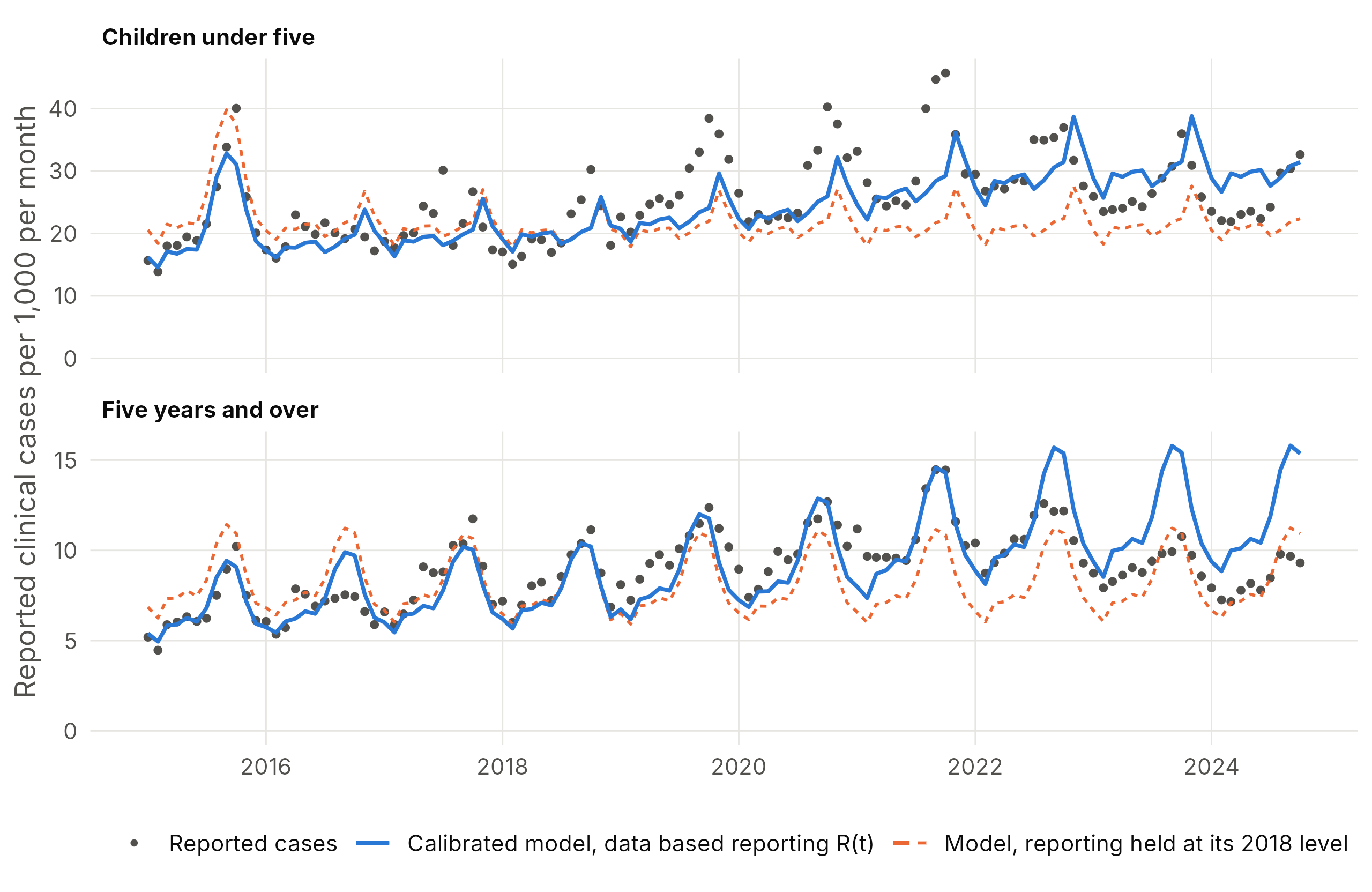

Figure S5: National monthly reported clinical cases per 1,000 (sum of the ten regions): reported, calibrated model, and model with reporting held at its 2018 level.

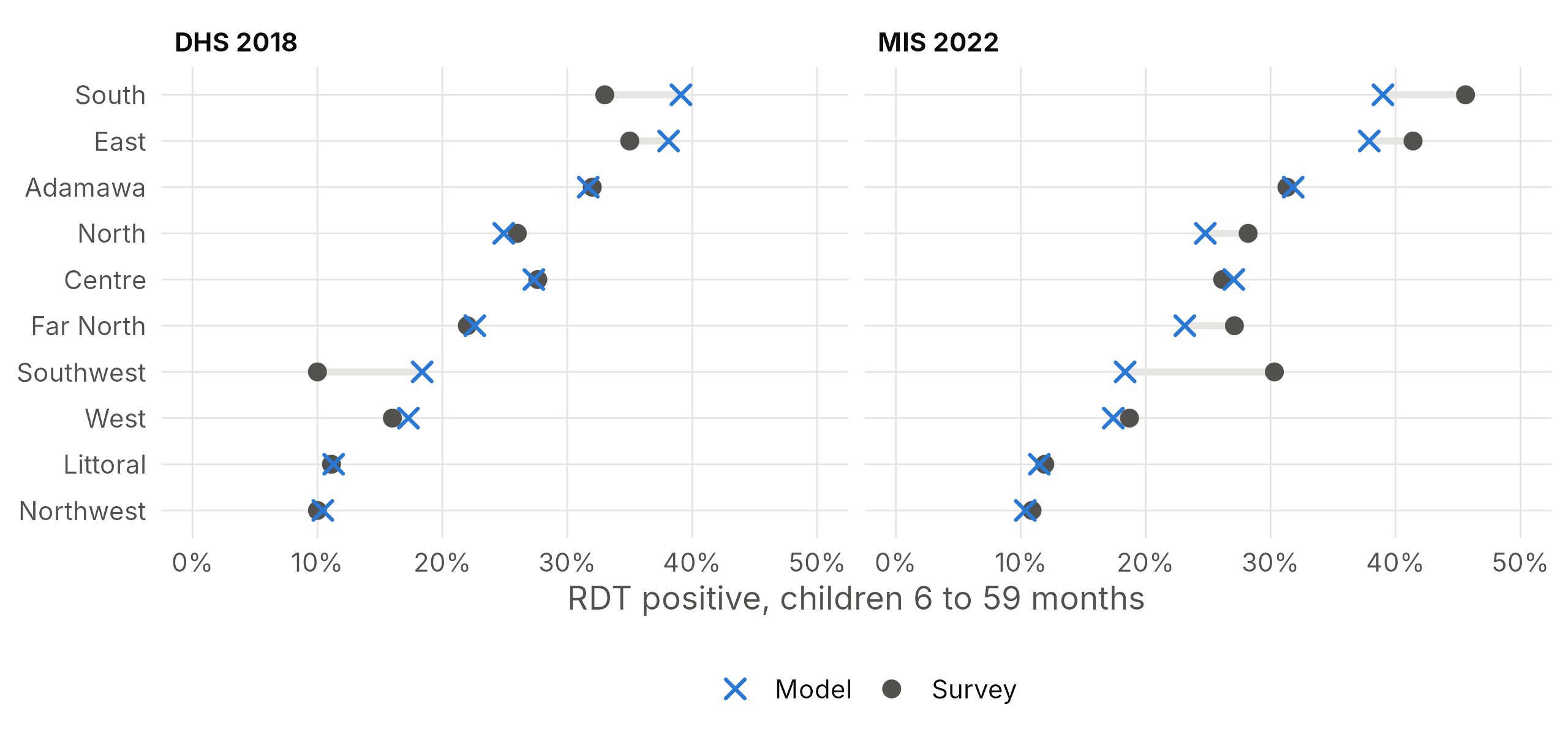

Figure S6: RDT prevalence in children aged 6 to 59 months in the 2018 and 2022 surveys (Institut National de la Statistique and ICF 2020; Institut National de la Statistique 2023) and in the calibrated model averaged over the fieldwork period of each survey.

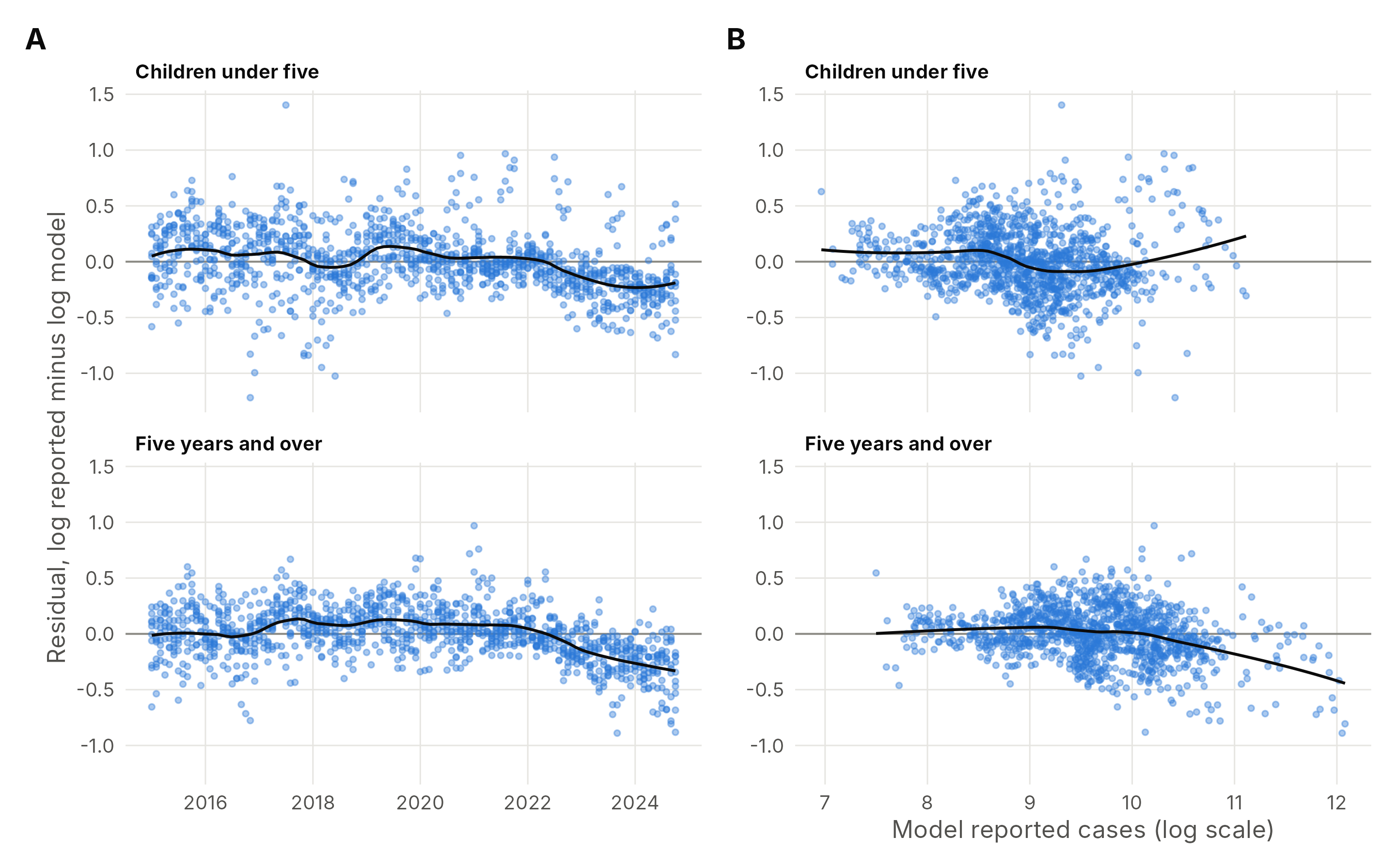

Figure S7: Residuals of the calibrated model (log reported minus log model cases, all regions, the residuals of the fit described in Section 2.3 of the main manuscript): (A) over time and (B) against the fitted values; black lines are local regression smooths.

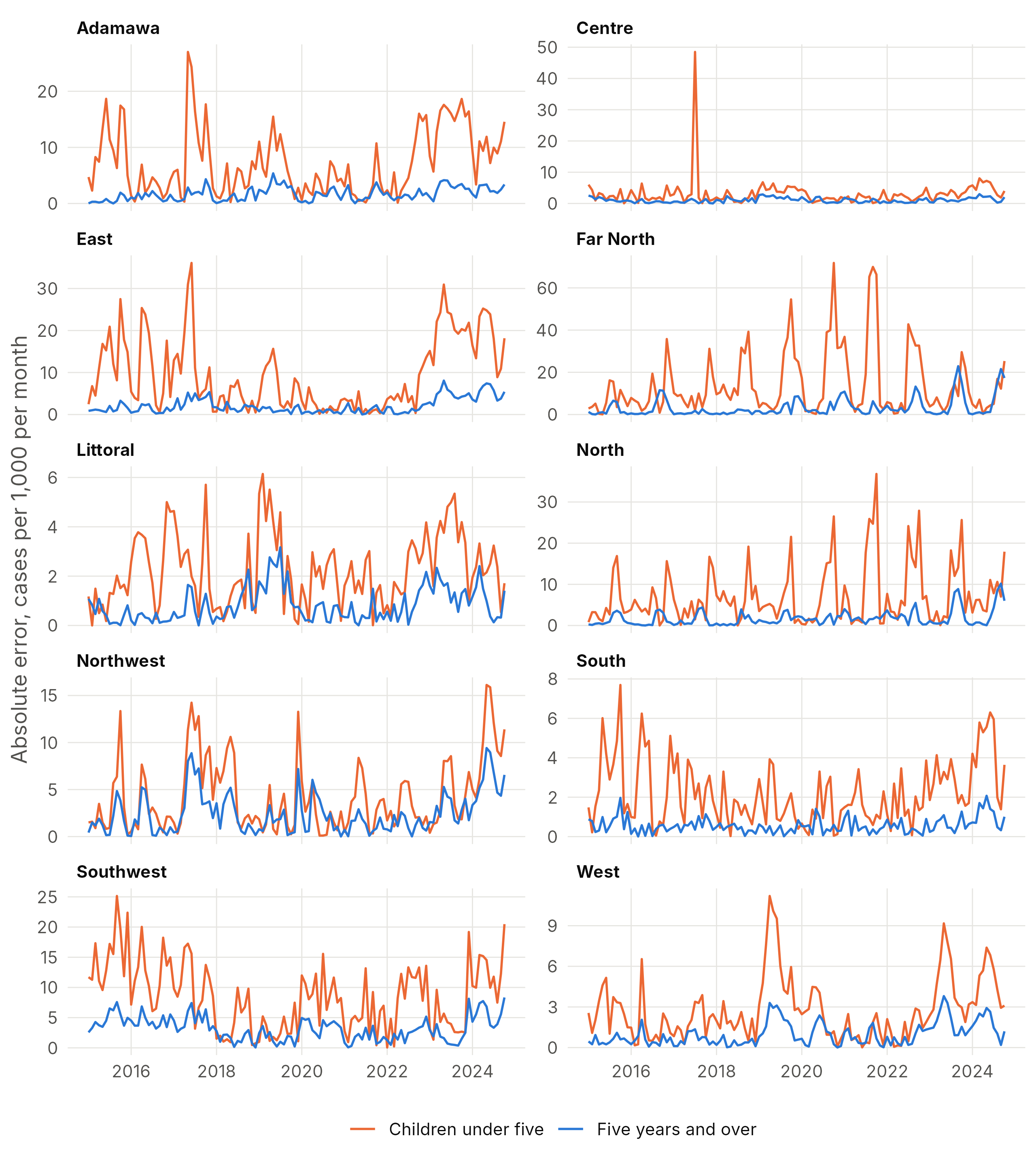

Figure S8: Absolute errors of the calibrated model (reported cases per 1,000 per month) by region and age group. The largest errors occur at the seasonal peaks of the North and Far North and in 2023 and 2024, when reported cases fell (Section 2.3 of the main manuscript).

### S6. Additional results

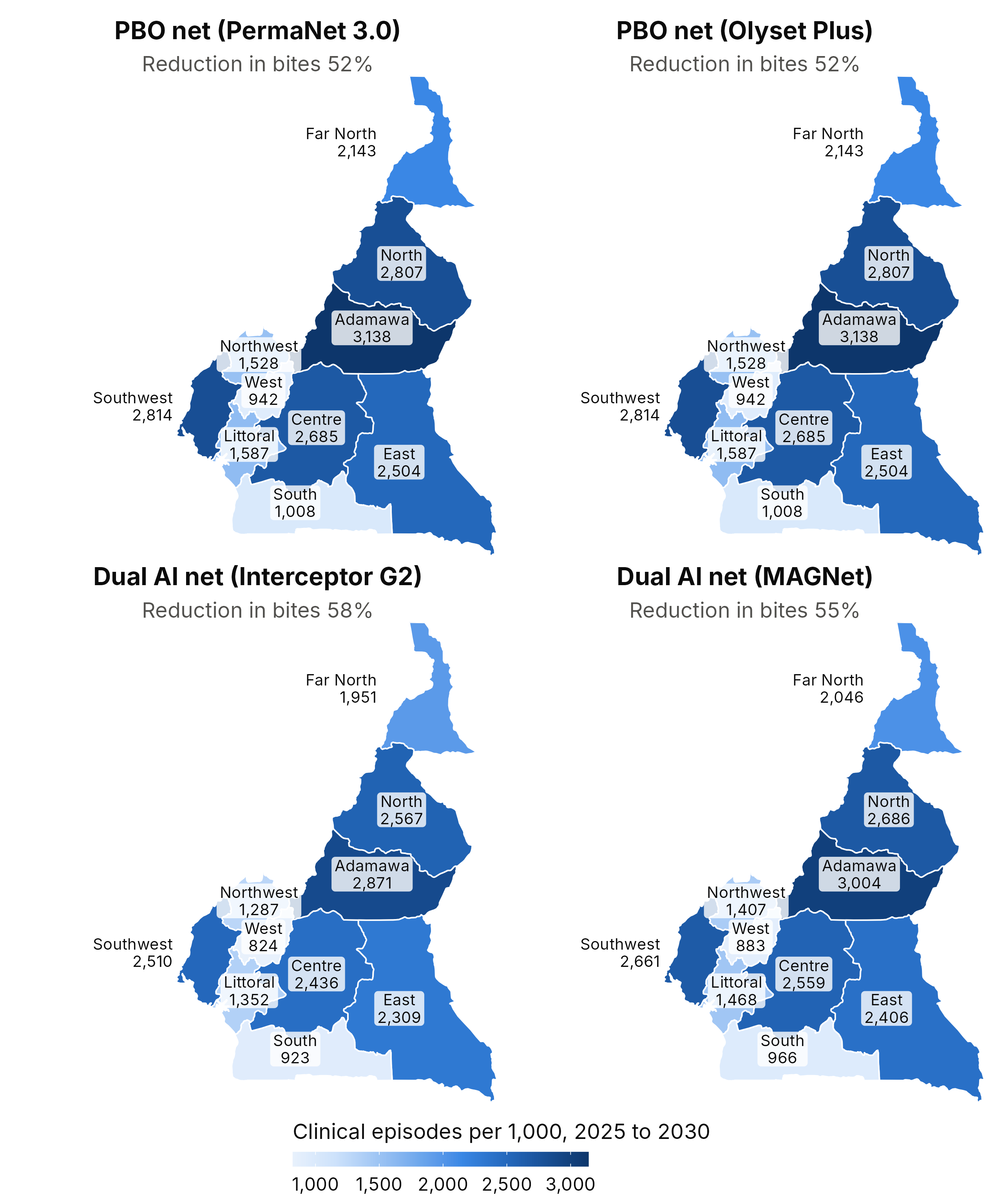

Figure S9: Cumulative clinical episodes per 1,000 under four net products at 70% coverage and 80% use, 2025 to 2030 (Mosha et al. 2022; World Health Organization 2023).

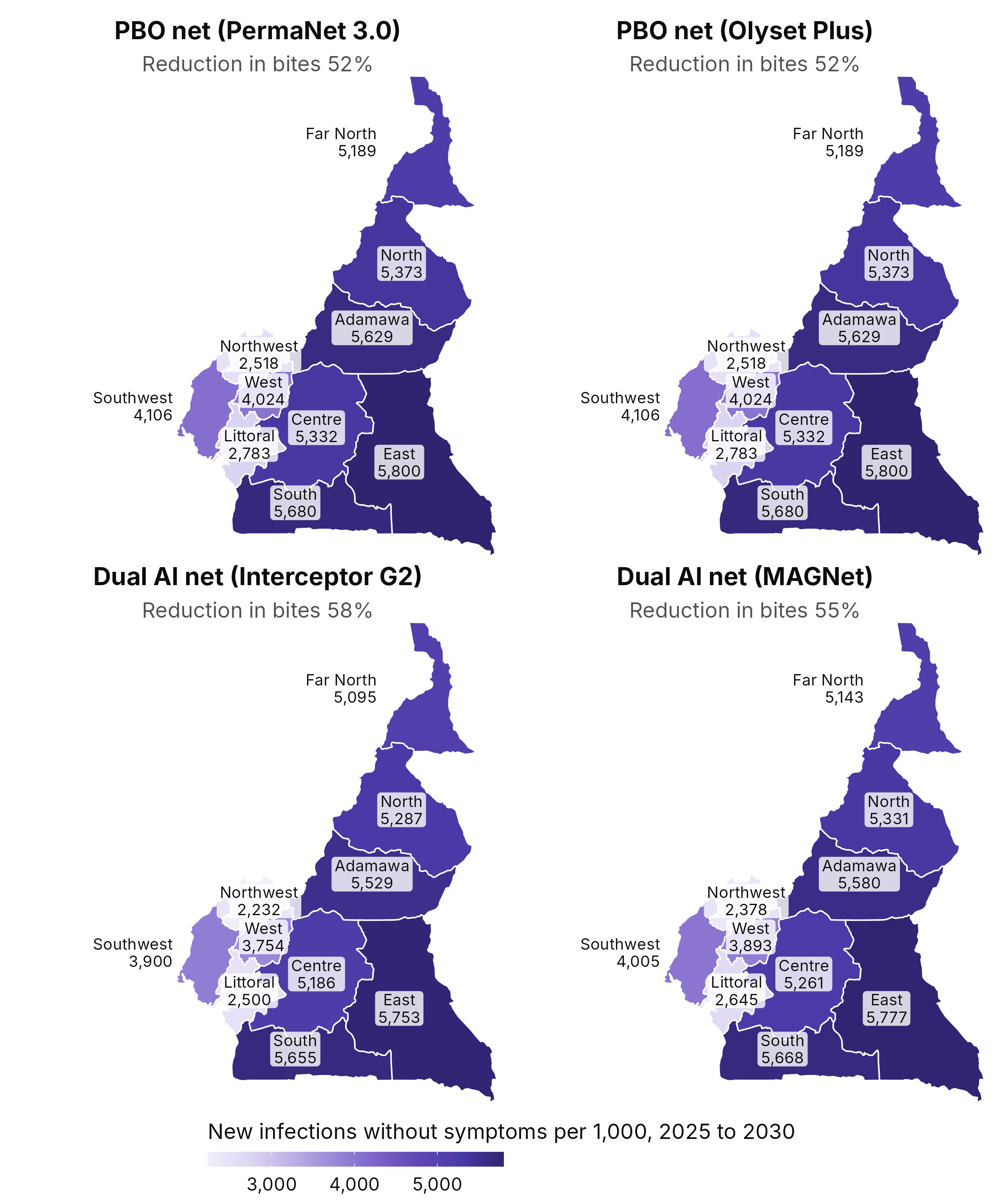

Figure S10: Cumulative new infections without symptoms per 1,000 under four net products, 2025 to 2030.

Table S8: National results under current interventions in 2025 and 2030, with 95% uncertainty intervals from the 200 parameter sets.

| Measure | 2025 | 2030 |
| --- | --- | --- |
| Clinical episodes per 1,000, children under five | 815 (691; 833) | 815 (691; 834) |
| Clinical episodes per 1,000, five years and over | 316 (284; 336) | 316 (283; 336) |
| Clinical episodes per 1,000, all ages | 393 (345; 410) | 392 (345; 410) |
| New infections without symptoms per 1,000 | 776 (711; 800) | 776 (711; 801) |
| Asymptomatic per symptomatic infection, children under five | 28.2 (26.0; 35.5) | 28.1 (25.9; 35.4) |
| Asymptomatic per symptomatic infection, five years and over | 141.6 (131.8; 154.9) | 141.6 (131.8; 154.9) |
| Asymptomatic per symptomatic infection, all ages | 106.1 (100.6; 117.2) | 106.1 (100.6; 117.2) |
| Share of asymptomatic infections in people aged five and over (%) | 91.7 (91.0; 92.3) | 91.7 (91.0; 92.3) |
| Share of clinical episodes in children under five (%) | 31.7 (29.0; 32.6) | 31.7 (29.0; 32.6) |

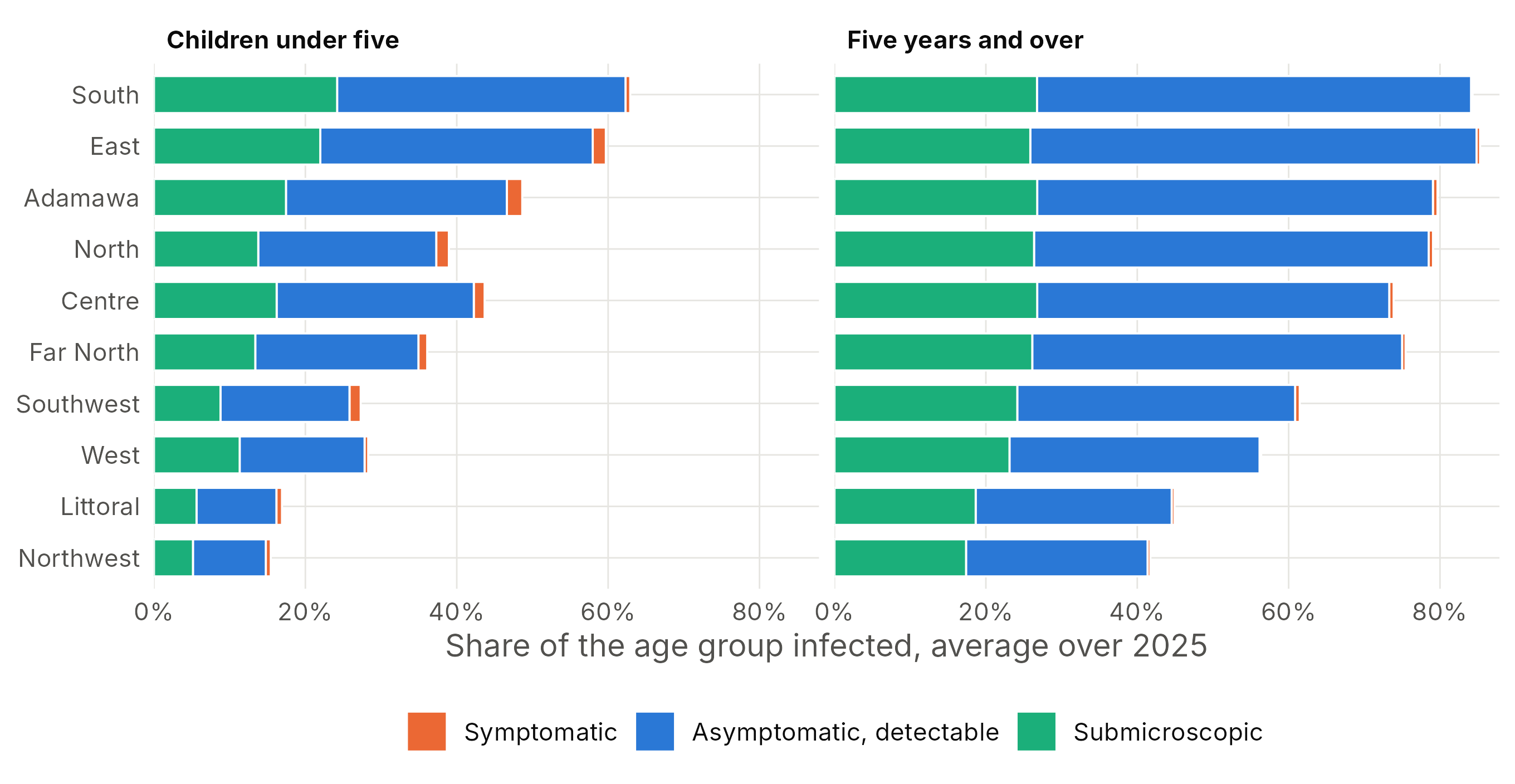

Figure S11: Share of each age group with a symptomatic infection, an asymptomatic infection detectable by microscopy or RDT, or a submicroscopic infection, by region, under current interventions, average over 2025.

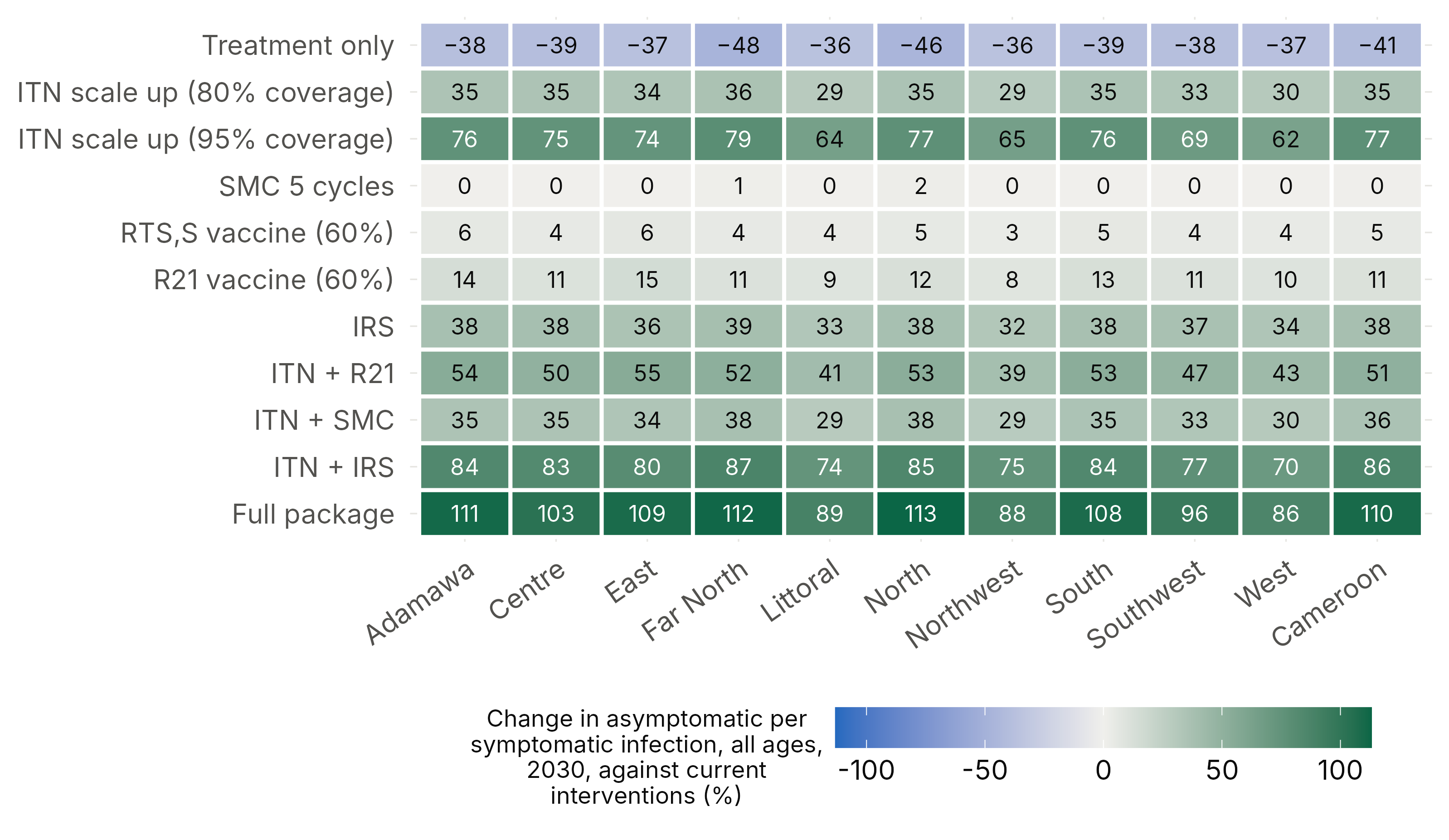

Figure S12: Change (%) in the number of people with asymptomatic infection per person with symptoms (all ages) in 2030 against current interventions, by region and scenario.

Table S9: SMC configurations in the North and Far North (both regions together) against no SMC, 2025 to 2030, with 95% uncertainty intervals.

| SMC configuration | Episodes averted per 1,000 under five, 2025 to 2030 | Reduction in episodes, under five (%) | Ratio, under five, 2030 |
| --- | --- | --- | --- |
| No SMC | reference | reference | 20.0 (16.7; 34.3) |
| Current SMC (July to October, 96.1%) | 3,207 (2,212; 3,449) | 36.3 (34.1; 38.9) | 26.3 (20.8; 47.2) |
| Monthly, 4 months (July to October) | 2,107 (1,467; 2,263) | 23.8 (22.5; 25.5) | 24.0 (19.3; 42.4) |
| Monthly, 5 months (June to October) | 2,285 (1,584; 2,468) | 25.9 (24.5; 27.7) | 24.3 (19.5; 43.1) |
| Every two months (July, September) | 844 (587; 918) | 9.5 (9.0; 10.5) | 21.5 (17.6; 37.4) |
| Monthly, 4 months, 90% coverage | 2,551 (1,770; 2,741) | 28.9 (27.3; 30.9) | 24.9 (20.0; 44.3) |
| Monthly, 4 months, 50% coverage | 1,385 (971; 1,487) | 15.7 (14.8; 16.8) | 22.6 (18.2; 39.5) |
| Extended, 6 months (May to October) | 2,406 (1,667; 2,593) | 27.2 (26.0; 28.7) | 24.5 (19.7; 43.5) |

Table S10: National results by scenario: cumulative clinical episodes per 1,000 and their reduction against current interventions, 2025 to 2030, and asymptomatic per symptomatic infection in 2030 by age group, with 95% uncertainty intervals.

| Scenario | Clinical episodes per 1,000, 2025 to 2030 | Reduction (%) | Asymptomatic per symptomatic infection, 2030: Under five | Asymptomatic per symptomatic infection, 2030: Five and over | Asymptomatic per symptomatic infection, 2030: All ages |
| --- | --- | --- | --- | --- | --- |
| Current interventions | 2,356 (2,070; 2,462) | reference | 28.1 (25.9; 35.4) | 141.6 (131.8; 154.9) | 106.1 (100.6; 117.2) |
| Treatment only | 4,586 (4,099; 4,779) | −94.7 (−100.8; −90.8) | 17.7 (16.5; 21.9) | 85.0 (78.6; 93.6) | 62.4 (59.1; 69.5) |
| No SMC | 2,501 (2,180; 2,594) | −6.1 (−6.8; −4.5) | 25.0 (23.2; 31.9) | 141.4 (131.6; 154.7) | 100.5 (95.8; 111.9) |
| PBO net (PermaNet 3.0) | 2,151 (1,886; 2,248) | 8.7 (8.5; 9.2) | 29.2 (26.9; 37.0) | 151.7 (141.3; 166.2) | 113.1 (107.3; 124.9) |
| PBO net (Olyset Plus) | 2,151 (1,886; 2,248) | 8.7 (8.5; 9.2) | 29.2 (26.9; 37.0) | 151.7 (141.3; 166.2) | 113.1 (107.3; 124.9) |
| Dual AI net (Interceptor G2) | 1,930 (1,682; 2,016) | 18.1 (17.6; 19.2) | 30.5 (28.1; 39.0) | 164.1 (152.8; 180.1) | 121.7 (115.6; 134.6) |
| Dual AI net (MAGNet) | 2,040 (1,784; 2,131) | 13.4 (13.1; 14.3) | 29.9 (27.5; 38.0) | 157.7 (147.0; 173.0) | 117.2 (111.4; 129.6) |
| ITN scale up (80% coverage) | 1,496 (1,287; 1,562) | 36.5 (35.7; 38.7) | 33.7 (31.0; 43.8) | 195.9 (180.8; 215.6) | 143.3 (135.8; 159.6) |
| ITN scale up (95% coverage) | 941 (794; 978) | 60.1 (58.7; 63.4) | 39.2 (36.2; 53.6) | 264.1 (240.5; 295.1) | 188.2 (178.0; 213.0) |
| SMC 5 cycles | 2,343 (2,057; 2,449) | 0.5 (0.4; 0.6) | 28.3 (26.1; 35.6) | 141.7 (131.8; 155.0) | 106.6 (101.0; 117.7) |
| RTS,S vaccine (60%) | 2,254 (1,978; 2,357) | 4.3 (4.0; 4.5) | 30.4 (27.9; 38.6) | 141.9 (132.1; 155.3) | 110.9 (104.9; 122.4) |
| R21 vaccine (60%) | 2,119 (1,856; 2,219) | 10.0 (9.3; 10.3) | 33.9 (31.0; 43.7) | 142.4 (132.6; 155.8) | 117.8 (111.2; 130.0) |
| IRS | 1,437 (1,235; 1,504) | 39.0 (37.9; 41.5) | 34.1 (31.5; 44.4) | 200.9 (185.4; 220.5) | 146.6 (139.1; 163.2) |
| ITN + R21 | 1,340 (1,158; 1,403) | 43.1 (42.1; 44.7) | 39.1 (35.7; 52.5) | 197.1 (181.8; 216.9) | 159.8 (150.6; 178.2) |
| ITN + SMC | 1,487 (1,280; 1,555) | 36.9 (35.9; 39.0) | 33.9 (31.2; 44.1) | 196.0 (180.9; 215.7) | 144.0 (136.4; 160.3) |
| ITN + IRS | 863 (719; 898) | 63.4 (61.8; 66.8) | 40.2 (37.2; 55.6) | 277.8 (252.8; 310.4) | 197.2 (186.8; 223.1) |
| Full package | 767 (645; 803) | 67.5 (65.9; 70.3) | 45.3 (41.6; 64.5) | 279.5 (254.2; 312.4) | 222.4 (209.2; 250.7) |

Table S11: Asymptomatic per symptomatic infection by region and age group under current interventions (2025 and 2030) and the full package (2030), with 95% uncertainty intervals.

| Region | Current interventions, 2025: Under five | Current interventions, 2025: Five and over | Current interventions, 2030: Under five | Current interventions, 2030: Five and over | Full package, 2030: Under five | Full package, 2030: Five and over |
| --- | --- | --- | --- | --- | --- | --- |
| Adamawa | 22.8 (18.7; 48.2) | 130.2 (109.7; 169.6) | 22.8 (18.6; 48.2) | 130.2 (109.8; 169.6) | 39.1 (28.4; 89.5) | 253.4 (205.5; 323.5) |
| Centre | 29.5 (25.2; 38.5) | 126.7 (115.2; 140.1) | 29.4 (25.1; 38.4) | 126.7 (115.2; 140.1) | 46.3 (37.2; 62.3) | 240.8 (214.7; 268.8) |
| East | 33.4 (26.4; 59.6) | 181.6 (159.9; 253.9) | 33.4 (26.3; 59.6) | 181.6 (159.9; 254.0) | 60.5 (41.0; 114.9) | 351.7 (305.8; 455.9) |
| Far North | 30.1 (22.6; 67.3) | 162.1 (131.5; 220.3) | 29.9 (22.4; 67.1) | 162.1 (131.5; 220.4) | 42.4 (28.8; 104.1) | 320.9 (249.2; 434.8) |
| Littoral | 21.9 (19.7; 24.0) | 118.0 (95.0; 150.4) | 21.7 (19.6; 23.7) | 118.0 (95.0; 150.4) | 31.2 (27.5; 37.4) | 202.1 (162.2; 265.4) |
| North | 22.3 (18.3; 52.6) | 136.6 (117.8; 169.9) | 22.3 (18.2; 52.5) | 136.6 (117.8; 169.9) | 34.0 (26.2; 84.7) | 267.5 (226.1; 322.4) |
| Northwest | 22.4 (21.7; 23.1) | 109.9 (91.5; 135.9) | 22.2 (21.5; 22.9) | 109.9 (91.5; 135.9) | 32.4 (30.7; 34.2) | 189.5 (158.9; 232.0) |
| South | 99.7 (87.5; 112.4) | 416.4 (391.9; 449.8) | 99.6 (87.2; 112.3) | 416.5 (391.9; 449.8) | 170.9 (138.2; 203.0) | 820.2 (763.5; 879.9) |
| Southwest | 17.5 (16.0; 18.8) | 99.0 (82.4; 122.3) | 17.4 (16.0; 18.7) | 99.0 (82.4; 122.3) | 25.5 (24.5; 26.6) | 175.1 (144.1; 220.8) |
| West | 57.8 (40.9; 103.4) | 266.0 (210.5; 347.4) | 57.4 (40.5; 102.8) | 266.1 (210.5; 347.5) | 76.3 (57.3; 142.4) | 451.5 (356.3; 625.7) |
| Cameroon | 28.2 (26.0; 35.5) | 141.6 (131.8; 154.9) | 28.1 (25.9; 35.4) | 141.6 (131.8; 154.9) | 45.3 (41.6; 64.5) | 279.5 (254.2; 312.4) |

The denominator of the ratio (main manuscript, Equation 7) counts all people with symptoms, treated or not. Table S12 gives the ratio with only untreated symptomatic people in the denominator. The ratio is then about twice as large, because about half of uncomplicated episodes are treated, but its changes between scenarios are almost the same.

The primary ratio is a point-prevalence measure: the number of people occupying asymptomatic infection states relative to the number occupying symptomatic infection states, including treated and untreated symptomatic people. It is not the ratio of incident infections, the proportion of transmission caused by asymptomatic carriers, or a measure of individual infectiousness. A larger ratio following intervention scale-up can occur when symptomatic prevalence declines more rapidly than asymptomatic prevalence; it does not, by itself, imply an increase in the absolute number of asymptomatic infections.

Table S12: Ratio of asymptomatic to symptomatic infection for all ages with all symptomatic people (treated or not) or only untreated symptomatic people in the denominator, and its change against current interventions, central estimates.

| Scenario | Year | All symptomatic in the denominator: Ratio, all ages | All symptomatic in the denominator: Change (%) | Untreated symptomatic only: Ratio, all ages | Untreated symptomatic only: Change (%) |
| --- | --- | --- | --- | --- | --- |
| Current interventions | 2025 | 106.1 | reference | 222.6 | reference |
| Current interventions | 2030 | 106.1 | reference | 222.6 | reference |
| Treatment only | 2025 | 62.8 | −40.8 | 131.5 | −40.9 |
| Treatment only | 2030 | 62.4 | −41.2 | 131.2 | −41.1 |
| ITN scale up (80% coverage) | 2025 | 143.8 | 35.5 | 302.5 | 35.9 |
| ITN scale up (80% coverage) | 2030 | 143.3 | 35.0 | 300.4 | 34.9 |
| R21 vaccine (60%) | 2025 | 109.0 | 2.7 | 228.7 | 2.7 |
| R21 vaccine (60%) | 2030 | 117.8 | 11.0 | 247.1 | 11.0 |
| Full package | 2025 | 204.8 | 93.0 | 433.6 | 94.7 |
| Full package | 2030 | 222.4 | 109.6 | 466.0 | 109.3 |

Bureau Central des Recensements et des Études de Population. 2010. “Troisième Recensement Général de la Population et de l’Habitat (RGPH 2005): rapport de présentation des résultats définitifs.” Yaoundé: BUCREP.

Charles, Giovanni, Peter Winskill, Hillary Topazian, Joseph Challenger, et al. 2025. “Malariasimulation: An Individual Based Model for Malaria.” R package version 3.0.0. <https://github.com/mrc-ide/malariasimulation>.

Cibulskis, Richard E., Maru Aregawi, Ryan Williams, Mac Otten, and Christopher Dye. 2011. “Worldwide Incidence of Malaria in 2009: Estimates, Time Trends, and a Critique of Methods.” *PLoS Medicine* 8 (12): e1001142. <https://doi.org/10.1371/journal.pmed.1001142>.

Datoo, Mehreen S., Alassane Dicko, Halidou Tinto, et al. 2024. “Safety and Efficacy of Malaria Vaccine Candidate R21/Matrix-M in African Children: A Multicentre, Double-Blind, Randomised, Phase 3 Trial.” *The Lancet* 403 (10426): 533–44. <https://doi.org/10.1016/S0140-6736(23)02511-4>.

Elzhov, Timur V., Katharine M. Mullen, Andrej-Nikolai Spiess, and Ben Bolker. 2023. “Minpack.lm: R Interface to the Levenberg-Marquardt Nonlinear Least-Squares Algorithm Found in MINPACK, Plus Support for Bounds.” R package version 1.2-4. <https://CRAN.R-project.org/package=minpack.lm>.

Funk, Chris, Pete Peterson, Martin Landsfeld, et al. 2015. “The Climate Hazards Infrared Precipitation with Stations: A New Environmental Record for Monitoring Extremes.” *Scientific Data* 2: 150066. <https://doi.org/10.1038/sdata.2015.66>.

Gavi, the Vaccine Alliance. 2025. “Cameroon’s Historic Malaria Vaccine Introduction Shows Signs of Success One Year On.” VaccinesWork, 21 January 2025. <https://www.gavi.org/vaccineswork/cameroons-historic-malaria-vaccine-introduction-shows-signs-success-one-year>.

Griffin, Jamie T., Neil M. Ferguson, and Azra C. Ghani. 2014. “Estimates of the Changing Age-Burden of *Plasmodium falciparum* Malaria Disease in Sub-Saharan Africa.” *Nature Communications* 5: 3136. <https://doi.org/10.1038/ncomms4136>.

Griffin, Jamie T., T. Déirdre Hollingsworth, Lucy C. Okell, et al. 2010. “Reducing *Plasmodium falciparum* Malaria Transmission in Africa: A Model-Based Evaluation of Intervention Strategies.” *PLoS Medicine* 7 (8): e1000324. <https://doi.org/10.1371/journal.pmed.1000324>.

Institut National de la Statistique. 2020. “2018 Demographic and Health Survey.” <https://ins-cameroun.cm/en/statistique/english-2018-demographic-and-health-survey/>.

Institut National de la Statistique. 2023. “Cameroon Malaria Indicator Survey 2022: Key Indicators Report.” Yaoundé: INS. <https://ins-cameroun.cm/wp-content/uploads/2025/07/Cameroon-MIS-2022-KIR_EN.pdf>.

Institut National de la Statistique, and ICF. 2020. “Enquête Démographique et de Santé du Cameroun 2018: fiche d’information sur le paludisme.” Yaoundé; Rockville: INS; ICF. <https://dhsprogram.com/pubs/pdf/OF44/OF44.PAL.F.pdf>.

Meremikwu, Martin M., Sarah Donegan, David Sinclair, Ekpereonne Esu, and Chioma Oringanje. 2012. “Intermittent Preventive Treatment for Malaria in Children Living in Areas with Seasonal Transmission.” *Cochrane Database of Systematic Reviews* 2: CD003756. <https://doi.org/10.1002/14651858.CD003756.pub4>.

Moré, Jorge J. 1978. “The Levenberg–Marquardt Algorithm: Implementation and Theory.” In *Numerical Analysis*, edited by G. A. Watson, 630:105–16. Lecture Notes in Mathematics. Berlin: Springer. <https://doi.org/10.1007/BFb0067700>.

Mosha, Jacklin F., Manisha A. Kulkarni, Eliud Lukole, et al. 2022. “Effectiveness and Cost-Effectiveness Against Malaria of Three Types of Dual-Active-Ingredient Long-Lasting Insecticidal Nets (LLINs) Compared with Pyrethroid-Only LLINs in Tanzania: A Four-Arm, Cluster-Randomised Trial.” *The Lancet* 399 (10331): 1227–41. <https://doi.org/10.1016/S0140-6736(21)02499-5>.

Petzold, Linda. 1983. “Automatic Selection of Methods for Solving Stiff and Nonstiff Systems of Ordinary Differential Equations.” *SIAM Journal on Scientific and Statistical Computing* 4 (1): 136–48. <https://doi.org/10.1137/0904010>.

Pryce, Joseph, Marty Richardson, and Christian Lengeler. 2018. “Insecticide-Treated Nets for Preventing Malaria.” *Cochrane Database of Systematic Reviews* 11: CD000363. <https://doi.org/10.1002/14651858.CD000363.pub3>.

RTS,S Clinical Trials Partnership. 2015. “Efficacy and Safety of RTS,S/AS01 Malaria Vaccine with or Without a Booster Dose in Infants and Children in Africa: Final Results of a Phase 3, Individually Randomised, Controlled Trial.” *The Lancet* 386 (9988): 31–45. <https://doi.org/10.1016/S0140-6736(15)60721-8>.

SMC Alliance. 2024. “Seasonal Malaria Chemoprevention (SMC) in Cameroon.” <https://www.smc-alliance.org/cameroon>.

Soetaert, Karline, Thomas Petzoldt, and R. Woodrow Setzer. 2010. “Solving Differential Equations in R: Package deSolve.” *Journal of Statistical Software* 33 (9): 1–25. <https://doi.org/10.18637/jss.v033.i09>.

United Nations, Department of Economic and Social Affairs, Population Division. 2024. “World Population Prospects 2024.” New York: United Nations. <https://population.un.org/wpp/>.

U.S. President’s Malaria Initiative. 2023. “Cameroon Malaria Profile, FY 2024.” <https://mesamalaria.org/wp-content/uploads/2025/04/CAMEROON_Malaria_Profile_PMI_FY_2024.pdf>.

Winskill, Peter, Hannah C. Slater, Jamie T. Griffin, Azra C. Ghani, and Patrick G. T. Walker. 2017. “The US President’s Malaria Initiative, *Plasmodium falciparum* Transmission and Mortality: A Modelling Study.” *PLoS Medicine* 14 (11): e1002448. <https://doi.org/10.1371/journal.pmed.1002448>.

World Food Programme. 2026. “Cameroon: Rainfall Indicators at Subnational Level.” Humanitarian Data Exchange. <https://data.humdata.org>.

World Health Organization. 2020. “World Malaria Report 2020.” Geneva: World Health Organization. <https://www.who.int/publications/i/item/9789240015791>.

World Health Organization. 2023. “WHO Publishes Recommendations on Two New Types of Insecticide-Treated Nets.” <https://www.who.int/news/item/14-03-2023-who-publishes-recommendations-on-two-new-types-of-insecticide-treated-nets>.

World Health Organization Regional Office for Africa. 2007. “Report on the Implementation of Indoor Residual Spraying in the WHO African Region.” <https://www.afro.who.int/sites/default/files/2017-06/report_on_the_implementation_of_irs_in_the_african_region_2007.pdf>.

World Health Organization Regional Office for Africa. 2024. “Cameroon Kicks Off Malaria Vaccine Rollout.” <https://www.afro.who.int/countries/cameroon/news/cameroon-kicks-malaria-vaccine-rollout>.
